# Pre-diagnostic characteristics of patients with lung cancer in Europe: a multinational case-control study

**DOI:** 10.64898/2026.12.10.26370137

**Authors:** Elin J Rowlands, Àlvar Roselló Serrano, Anna Palomar-Cros, Irene López-Sánchez, Talita Duarte-Salles, Raivo Kolde, Eleanor Davies, James T Brash, Caroline Eteve-Pitsaer, Antonella Delmestri, Wai Yi Man, Daniel Prieto Alhambra, Eng Hooi Tan, Danielle Newby, OPTIMA Consortium

## Abstract

**Background:** Lung cancer is the leading cause of cancer-related mortality worldwide. Although clinical features preceding diagnosis have been investigated, less is known about their occurrence and variation across European healthcare databases. We aimed to characterise these features in patients with lung cancer compared with matched controls across eight European databases.

**Methods:** We conducted a matched case-control study across eight databases in seven European countries (2003–2022). Adults with a recorded diagnosis of lung cancer were matched 1:1 by age and sex to individuals without lung cancer. Clinical concepts recorded 365 to 31 days before diagnosis and more than 365 days before diagnosis were compared in cases versus controls using standardised mean differences (SMDs), with SMD ≥0·1 indicating imbalance.

**Findings:** Across all databases there were 164,031 eligible lung cancer patients, with mean age 67-73 years with 53·4%-77·2% males. During the 365 to 31 days before diagnosis, 88 unique clinical concepts showed imbalances (SMD ≥0·1), and more common in cancer cases, including lower respiratory tract infections (SMD range 0·10–0·41), cough (0·12–0·40), dyspnoea (0·14–0·32), gastrointestinal symptoms (0·10–0·28), anaemia (0·10–0·21) and back pain (0·11–0·25). More than 365 days before diagnosis, 62 unique clinical concepts showed imbalances, including COPD-related conditions (0·10–0·56), nicotine-related diagnoses (0·15–0·38) and cardiovascular and metabolic conditions. Several clinical concepts were more common in cases across multiple databases, although their occurrence and magnitude of imbalance varied.

**Interpretation:** Routinely collected healthcare data enabled the characterisation of a broad range of respiratory and non-respiratory clinical features recorded before lung cancer diagnosis, highlighting both similarities and variation across European healthcare databases. These findings provide a foundation for further research into their potential role in supporting earlier lung cancer recognition.

**Funding:** OPTIMA has received funding from the Innovative Medicines Initiative 2 (IMI2) Joint Undertaking under grant agreement No. 101034347.

**Research in context:** *Evidence before this study:* Previous research has identified respiratory symptoms, including haemoptysis, cough and dyspnoea, associated with lung cancer diagnosis. Other studies using routinely collected healthcare data have identified a broader range of respiratory and non-respiratory clinical features recorded before diagnosis. However, much of the existing evidence comes from individual healthcare settings or studies examining predefined symptoms, with limited evidence on variation in recorded clinical features across several European healthcare databases.

*Added value of this study:* This study extends existing evidence through a large-scale, data-driven characterisation of clinical features recorded before lung cancer diagnosis across eight harmonised healthcare databases from seven European countries. Rather than restricting analyses to predefined symptoms, we systematically evaluated clinical concepts across two pre-diagnostic observation windows, comparing patients with lung cancer with age- and sex-matched controls. This approach identified both respiratory and non-respiratory features and highlighted similarities and variation in recorded clinical information across healthcare settings.

*Implications of all the available evidence:* Our findings highlight the potential of routinely collected healthcare data to improve understanding of clinical features preceding lung cancer diagnosis. Further research should investigate whether combinations and temporal patterns of these features, alongside established risk factors, could contribute to risk stratification and earlier recognition of lung cancer.

## Introduction

Lung cancer is the leading cause of cancer-related mortality worldwide.(1) New diagnoses are predicted to nearly double by 2070 highlighting its continuing contribution to global morbidity and mortality globally.(2)

Despite declining smoking prevalence in many countries and improvements in the management of lung cancer, delayed diagnosis continues to be a major barrier and challenge to improving patient outcomes.(3–5) Although evidence shows survival outcomes have improved over recent decades, prognosis remains poor for many patients, highlighting the continued importance of earlier recognition and diagnosis.(6)

Early recognition of lung cancer remains challenging as patients may present with a range of non-specific symptoms. While established respiratory symptoms, including cough, dyspnoea and haemoptysis, are recognised in clinical guidance for the investigation of suspected lung cancer (5, 7) studies have also identified a broader range of non-respiratory symptoms and conditions recorded before diagnosis.(5, 8, 9) General practitioners and other healthcare professionals therefore play an important role in recognising potentially relevant clinical features and initiating appropriate timely diagnostic investigations. Alongside symptom-based recognition, lung cancer screening using low-dose computed tomography is increasingly being implemented to support earlier detection among individuals at increased risk, with eligibility largely informed by factors such as age and smoking history.(10) A better understanding of the range of clinical features recorded before diagnosis may help inform future research into earlier recognition and risk stratification for lung cancer.

Routinely collected electronic healthcare data provide opportunities to investigate clinical features preceding lung cancer diagnosis across large and diverse populations. Previous research has explored changes in healthcare utilisation before cancer diagnosis as a potential opportunity for earlier detection.(11) However, differences in data completeness, clinical coding practices and healthcare utilisation may also influence how clinical features are captured across healthcare settings. In addition, information on established risk factors, such as smoking and family history, may be incompletely recorded in routine healthcare data.(12, 13) The increasing availability of harmonised real-world data offers opportunities to systematically characterise recorded clinical information across multiple databases using standardised analytical approaches.

The OPTIMA public-private partnership was established in 2021 to support research aimed at improving outcomes for patients with breast, lung and prostate cancer, including through the use of artificial intelligence and real-world data. Through its federated approach, OPTIMA provide opportunities to conduct standardised analyses across multiple European healthcare databases. In this study we aimed to characterise clinical features recorded before lung cancer diagnoses across eight healthcare databases from seven European countries. Using a data-driven approach we compared recorded features between cancer cases and controls without cancer across two different pre-diagnostic windows, to identify differences in recorded clinical features and examine their variation across databases.

## Methods

### Study design, setting and data sources

We conducted a matched case-control study using routinely collected healthcare data from eight databases across seven European countries. The study included four databases from the THIN® The Health Improvement Network - A Cegedim Proprietary database, comprising electronic health records from general practitioners and specialists in Belgium, Italy, Romania and Spain (14); the Clinical Practice Research Datalink (CPRD) Gold, a primary care database from the United Kingdom (15); the Information System for Research in Primary Care (SIDIAP), a primary care database from the Catalonia, Spain, linked to hospital discharge records including diagnosis and procedures recorded during hospitalisation (16); the Estonian Biobank (EstBB), a population-based biobank linked to national health, cancer and death registries (17); and the IQVIA Disease Analyzer Germany database (DA Germany), containing electronic health records from general practitioners and specialists.(18)

All data sources were mapped to the Observational Medical Outcomes Partnership Common Data Model (OMOP CDM) (19), enabling federated analyses in which each data partner executed standardised code locally without sharing patient-level data.

All databases received approval or a waiver from their institutional review boards following their institutional governance guidelines.

### Study participants

Eligible individuals were aged 18 years and older with a recorded diagnosis of lung cancer, and at least 365 days of prior observation. Each lung cancer case was matched 1:1 to an individual without a recorded diagnosis of lung cancer, based on year of birth and sex. Matched individuals were selected randomly without replacement and assigned the index date of their corresponding lung cancer case. Matched individuals were not required to have at least one year of prior observation. The study period was from 1^st^ January 2003 to 31^st^ December 2022, although the start and end dates varied according to the availability of useable data within each database (**Supplementary Table S1**).

### Lung cancer definition

Lung cancer cases were identified using diagnostic codes from Systematized Nomenclature of Medicine Clinical Terms (SNOMED CT) diagnostic codes, International Classification of Diseases for Oncology (third edition ICD-O-3) codes, Medical Dictionary for Regulatory Activities (MedDRA) and Nebraska Lexicon codes. Codes corresponding to malignant neoplasms of the lung, bronchus and trachea, encompassing both small and non-small cell lung cancers were included with codes for non-malignant neoplasms, melanoma, sarcoma and lymphoma excluded.

The lung cancer code list were developed through an iterative process using the principles of standardized and reproducible phenotyping and reviewed using the PhenotypeR R package.(20) The lung cancer code list is provided in **Supplementary Table S2** with all analytical code for the study publicly available at (https://codebase.helmholtz.cloud/optima-public/lung-cancer-incidence-and-characterisation/lung-cancer-incidence-and-characterisation-study).

### Statistical methods

Baseline characteristics of lung cancer cases were summarised separately for each database including demographics, recorded comorbidities any time prior and medication use the year before cancer diagnosis. Continuous variables were summarised using mean and standard deviations (SD) and categorical variables were reported using counts and percentages.

Large-scale characterisation was performed separately for each database by comparing lung cancer cases with controls. All signs, symptoms and conditions recorded in the OMOP CDM Condition domain were evaluated were evaluated at the individual clinical concept level.

Clinical concepts were examined during two observation windows relative to the index date for cases and controls: (1) 365 to 31 days before index, to characterise clinical features preceding lung cancer diagnosis while reducing capture of the immediate diagnostic period; and (2) more than 365 days before index, to characterise previously recorded conditions and comorbidities.

For each clinical concept, the proportion of individuals with at least one recorded occurrence during the respective observation window was calculated separately for lung cancer cases and matched controls. Differences between groups were quantified using standardised mean differences (SMDs). Positive SMDs greater than or equal to 0.1 were retained. (21) This threshold was used as a pragmatic guide to prioritise imbalance in recorded prevalence. SMDs were calculated for individual clinical concepts, which were subsequently grouped into broader clinical categories for descriptive purposes to facilitate interpretation and visualisation. Reported SMD ranges reflect the individual concepts within each category rather than aggregated category-level estimates.

Analyses were conducted using version 4.2.3 and the CohortCharacteristics R package.(22) To avoid patient reidentification we do not report results with fewer than ten cases.

### Role of funding source

The funders had no role in the study design; data collection, management, analysis or interpretation; manuscript preparation, review or approval; or the decision to submit the manuscript for publication.

## Results

There were 164,031 individuals with a recorded lung cancer diagnosis included across eight databases from seven European countries. The largest cohorts were from SIDIAP (n=60,822), CPRD GOLD (n=51,963) and DA Germany (n=41,770), while the smallest was from the EstBB (n=660).

Attrition diagrams showing how the final study populations were obtained for this study are shown in **Figure 1**. A Shiny dashboard showing all the results from this study can be found here: https://optima.hzdr.de/shiny-public/app/lung-cancer-characterisation.

**Figure 1.**
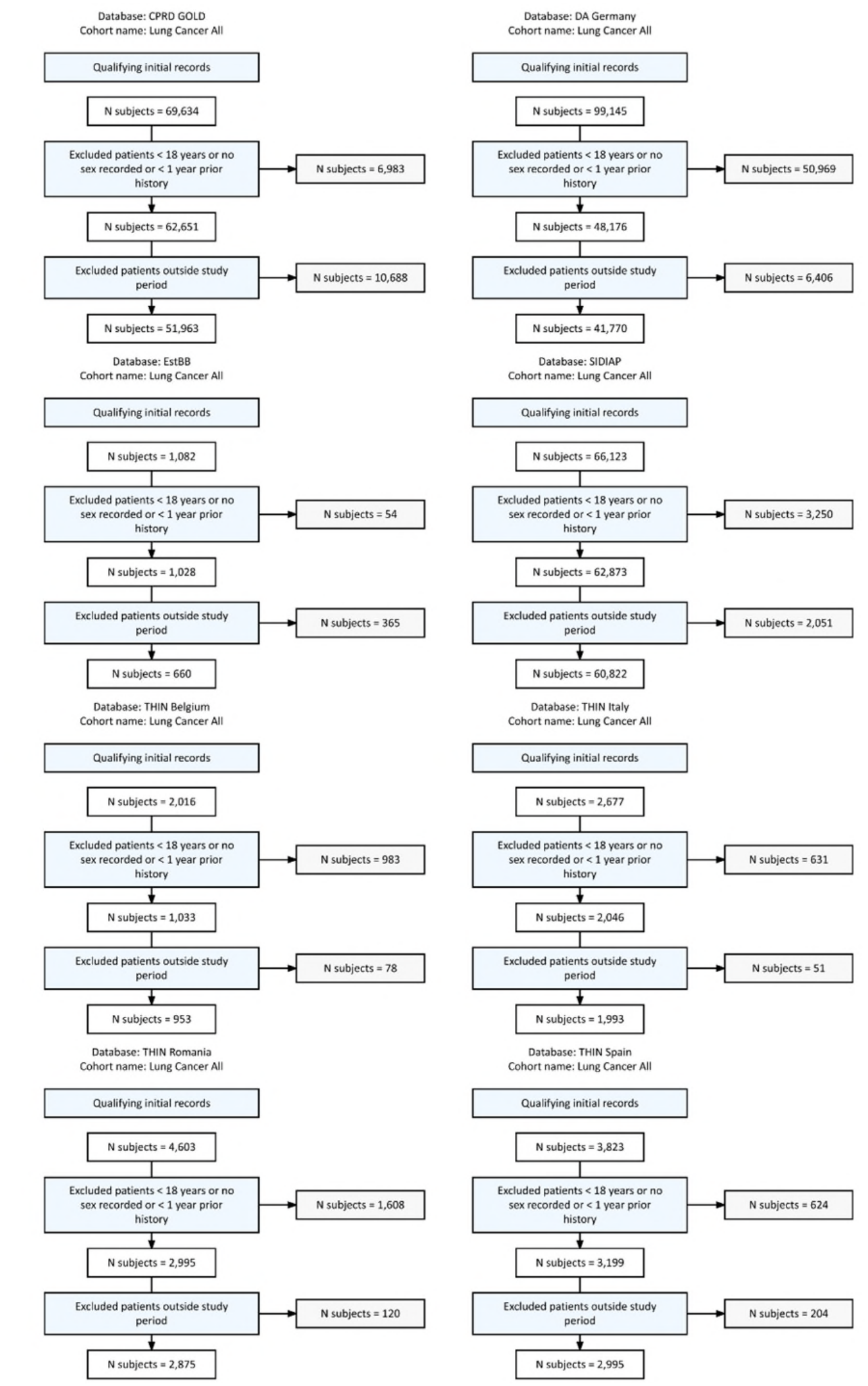
Lung cancer cohort attrition by database showing the selection of eligible lung cancer cases across each database, including the application of age and prior observation requirements and the number of individuals retained at each stage.

The baseline characteristics for lung cancer cases for each database are presented in **Table 1**. The mean age at diagnosis ranged from 66 for THIN Belgium to 72 years for CPRD Gold, with males accounting from 53.4% to 77.2% of cases across the different databases. Commonly recorded conditions any time prior to index date included hypertension (28.0%-71.7%), chronic obstructive pulmonary disease (COPD; 11.7%-38.8%) and hyperlipidaemia (10.4%–44.3%). Frequently recorded medications in the year prior to index date included drugs for obstructive airway diseases (22.5%-45.5%), systemic antibacterials (23.1%-67.5%) and anti-inflammatory and antirheumatic drugs (25.9%-56.6%).

**Table 1:** Baseline characteristics of lung cancer patients for each database.

| **Database** | **CPRD Gold** | **EstBB** | **SIDIAP** | **DA Germany** | **THIN Belgium** | **THIN Spain** | **THIN Italy** | **THIN Romania** |
|---|---|---|---|---|---|---|---|---|
| Number subjects | 51,963 | 660 | 60,822 | 41,770 | 953 | 2,995 | 1,993 | 2,875 |
| Age Mean (SD) | 71·7 (10·4) | 67·6 (11·0) | 68·8 (11·6) | 68·28 (11·2) | 65·5 (14·7) | 67·7 (11·1) | 70·8 (10·8) | 67·3 (10·1) |
| Sex Male N (%) | 27,745 (53·4%) | 358 (54·2%) | 46,969 (77·2%) | 24,674 (59·1%) | 613 (64·3%) | 2,076 (69·3%) | 1,270 (63·7%) | 1,995 (69·4%) |
| **Recoded conditions any time prior up to 1 days prior to index date (N %)** |  |  |  |  |  |  |  |  |
| Asthma | 5,534 (10·7%) | 164 (24·9%) | 1,915 (3·15%) | 4,883 (11·7%) | 197 (20·7%) | 140 (4·67%) | 71 (3·56%) | 249 (8·66%) |
| Chronic Obstructive Pulmonary Disease (COPD) | 12,865 (24·8%) | 210 (31·8%) | 16,084 (26·4%) | 12,024 (28·8%) | 370 (38·8%) | 888 (29·7%) | 234 (11·7%) | 933 (32·5%) |
| Depressive disorder | 7,268 (14·0%) | 218 (33·0%) | 6,703 (11·0%) | 7,550 (18·1%) | 205 (21·5%) | 472 (15·8%) | 85 (4·26%) | 300 (10·4%) |
| Cerebrovascular disease | 4,375 (8·42%) | 112 (17·0%) | 3,392 (5·58%) | 4,670 (11·2%) | 67 (7·03%) | 209 (6·98%) | 140 (7·02%) | 712 (24·8%) |
| Hypertension | 14,559 (28·0%) | 480 (72·7%) | 25,454 (41·9%) | 20,091 (48·1%) | 440 (46·2%) | 1,482 (49·5%) | 763 (38·3%) | 2,060 (71·7%) |
| Hyperlipidaemia | 5,379 (10·4%) | 250 (37·9%) | 17,358 (28·5%) | 11,953 (28·6%) | 335 (35·2%) | 1,328 (44·3%) | 269 (13·5%) | 1,170 (40·7%) |
| Type 2 Diabetes | 5,890 (11·3%) | 127 (19·2%) | 12,320 (20·3%) | 7,248 (17·4%) | 113 (11·9%) | 583 (19·5%) | 112 (5·62%) | 427 (14·8%) |
| Anaemia | 4,696 (9·04%) | 150 (22·7%) | 9,932 (16·3%) | 4,667 (11·2%) | 71 (7·45%) | 470 (15·7%) | 116 (5·82%) | 380 (13·2%) |
| Ischaemic heart disease | 7,011 (13·5%) | 265 (40·2%) | 6,362 (10·5%) | 8,754 (21·0%) | 121 (12·7%) | 362 (12·1%) | 193 (9·68%) | 1,179 (41·0%) |
| Chronic kidney disease | 7,367 (14·2%) | 52 (7·88%) | 7,015 (11·5%) | 4,059 (9·72%) | 23 (2·41%) | 226 (7·55%) | 92 (4·62%) | 103 (3·58%) |
| **Recorded medications 365 to 1 days prior to index date (N %)** |  |  |  |  |  |  |  |  |
| Lipid modifying agents | 22,779 (43·8%) | 180 (27·3%) | 24,118 (39·7%) | 7,742 (18·5%) | 299 (31·4%) | 1,218 (40·7%) | 670 (33·6%) | 972 (33·8%) |
| Drugs used in diabetes | 5,758 (11·1%) | 92 (13·9%) | 12,447 (20·5%) | 4,318 (10·3%) | 107 (11·2%) | 602 (20·1%) | 312 (15·6%) | 128 (4·45%) |
| Immunosuppressants | 1,018 (1·96%) | 20 (3·03%) | 1,021 (1·68%) | 374 (0·90%) | 18 (1·89%) | 48 (1·60%) | 19 (0·95%) | 13 (0·45%) |
| Diuretics | 15,678 (30·2%) | 107 (16·2%) | 14,530 (23·9%) | 6,484 (15·5%) | 125 (13·1%) | 533 (17·8%) | 429 (21·5%) | 849 (29·5%) |
| Drugs for obstructive airway disease | 23,628 (45·5%) | 208 (31·5%) | 27,690 (45·5%) | 9,405 (22·5%) | 237 (24·9%) | 1,138 (38·0%) | 558 (28·0%) | 886 (30·8%) |
| Antithrombotics | 8,751 (16·8%) | 109 (16·5%) | 11,938 (19·6%) | 4,830 (11·6%) | 336 (35·3%) | 1,019 (34·0%) | 850 (42·7%) | 471 (16·4%) |
| Renin–Angiotensin System (RAS)-Acting Agents | 17,484 (33·7%) | 304 (46·1%) | 25,663 (42·2%) | 11,960 (28·6%) | 245 (25·7%) | 1,196 (39·9%) | 848 (42·6%) | 1,185 (41·2%) |
| Antidepressants | 13,379 (25·8%) | 84 (12·7%) | 12,099 (19·9%) | 3,328 (7·97%) | 173 (18·2%) | 640 (21·4%) | 271 (13·6%) | 59 (2·05%) |
| Antibacterials systemic | 35,077 (67·5%) | 359 (54·4%) | 30,887 (50·8%) | 9,667 (23·1%) | 387 (40·6%) | 1,466 (49·0%) | 1,146 (57·5%) | 1,095 (38·1%) |
| Anti-inflammatory antirheumatic | 21,751 (41·9%) | 304 (46·1%) | 34,397 (56·6%) | 10,802 (25·9%) | 377 (39·6%) | 1,497 (50·0%) | 1,121 (56·3%) | 959 (33·4%) |

Large-scale characterisation comparing patients with lung cancer with matched controls identified several imbalanced clinical concepts with SMD ≥0·1. During the observation window spanning 365 to 31 days before index date, 154 clinical concepts across all databases were imbalanced representing 88 unique concepts. These were subsequently grouped into 27 broader clinical categories for descriptive purposes. While some clinical concepts were imbalanced (SMD ≥0·1) across multiple databases, other concepts were identified in fewer databases, with the magnitude of imbalances also varying across databases (**Figure 2**).

**Figure 2.**
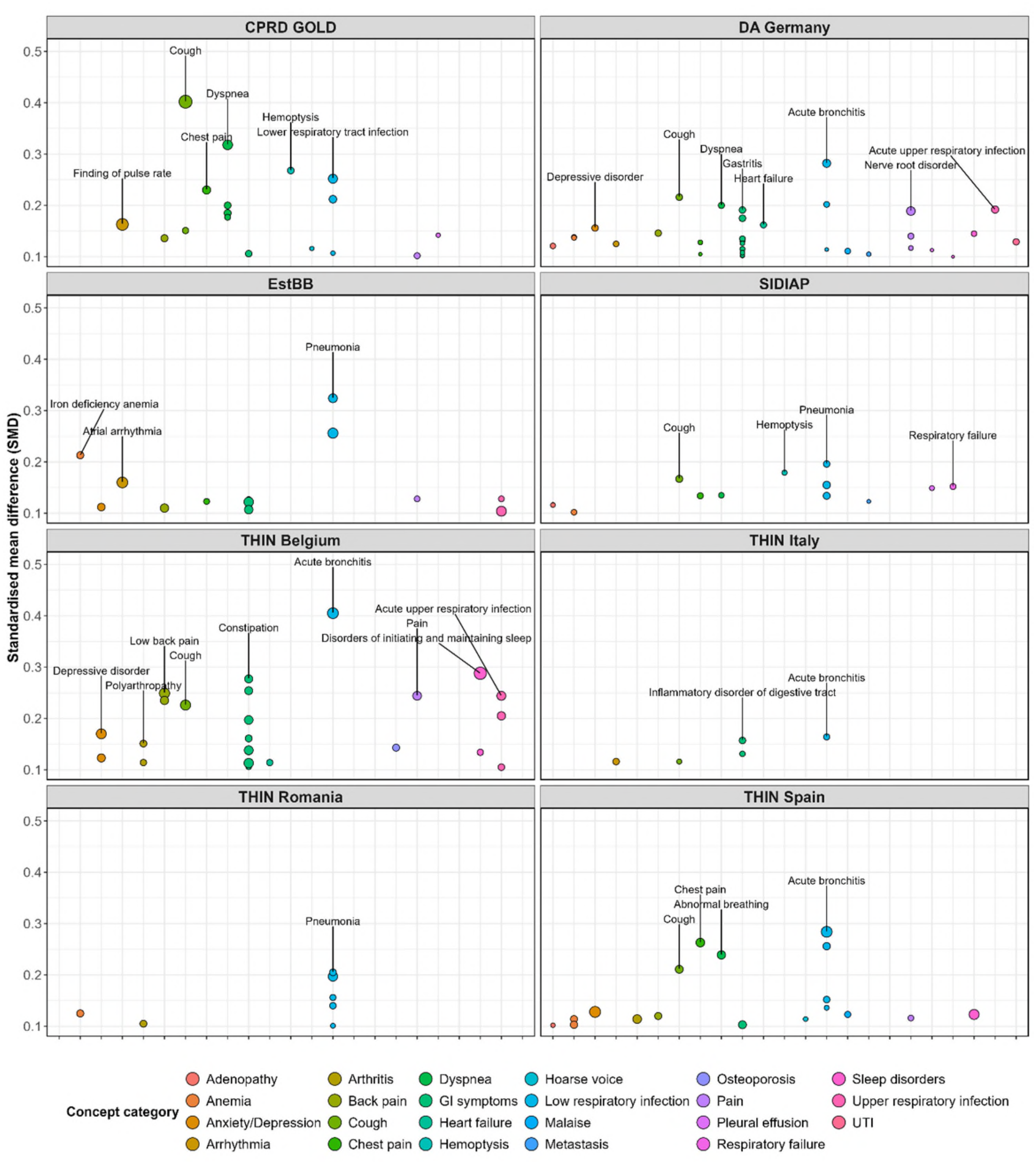
Standardised mean differences in recorded clinical concepts between patients with lung cancer and age- and sex-matched controls across eight databases during the observation window 365–31 days before the index date. Each point represents an individual clinical concept within a database, coloured according to its broader clinical category. Clinical categories were assigned for descriptive purposes only, and SMDs were calculated at the individual concept level. Selected clinical concepts are labelled. SMDs ≥0·1 were used to identify imbalanced concepts.

**Figure 3.**
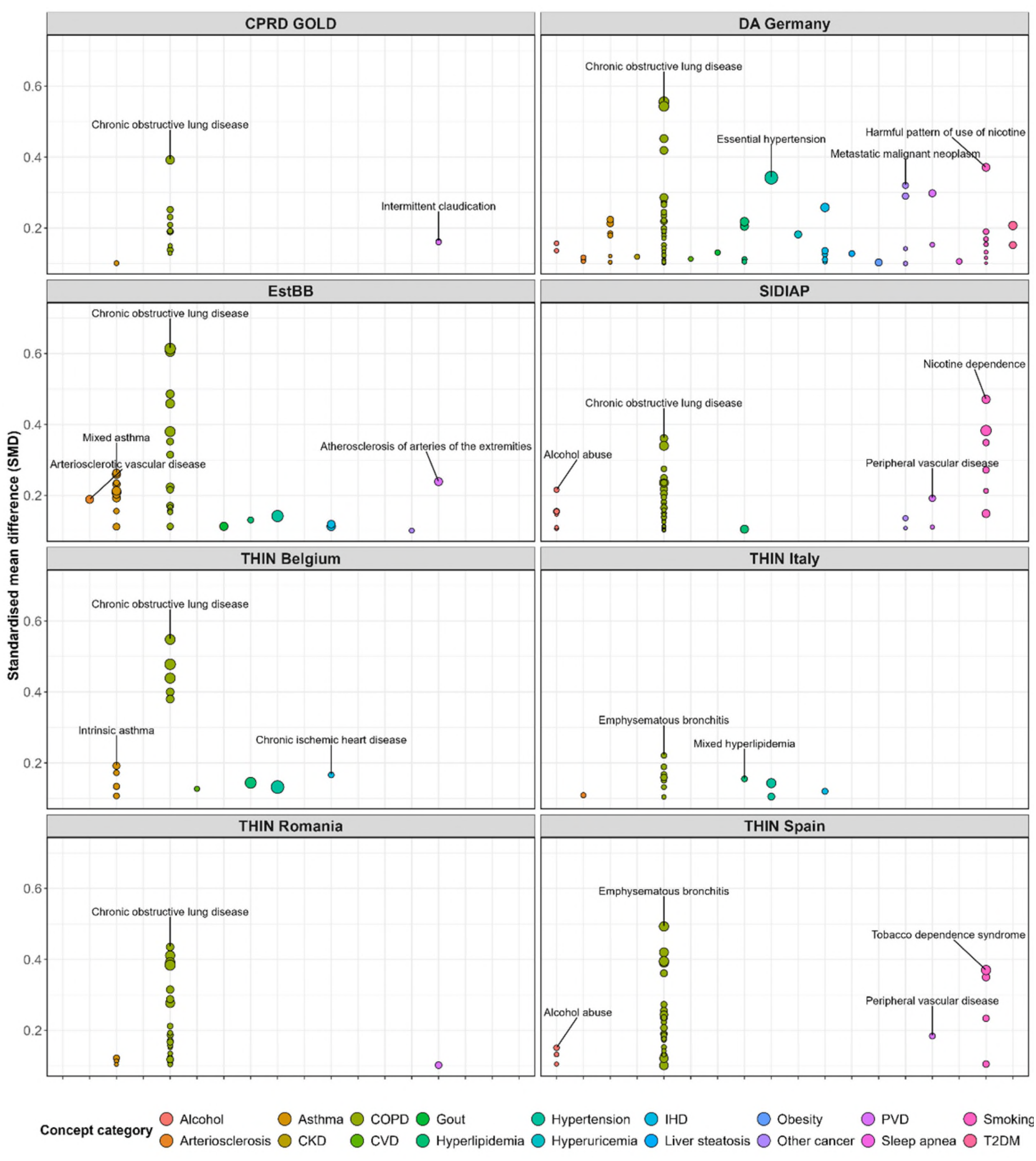
Standardised mean differences in recorded clinical concepts between patients with lung cancer and age- and sex-matched controls across eight databases during the observation window any time prior to 365 days before the index date. Each point represents an individual clinical concept within a database, coloured according to its broader clinical category. Clinical categories were assigned for descriptive purposes only, and SMDs were calculated at the individual concept level. Selected clinical concepts are labelled. SMDs ≥0·1 were used to identify imbalanced concepts.

Respiratory-related conditions and symptoms were frequently represented among the imbalanced concepts, including those grouped under lower respiratory tract infections (SMD range: 0·10–0·41), cough (0·12–0·40), dyspnoea (0·14–0·32) and COPD exacerbations (0·13–0·26). Concepts grouped under lower respiratory tract infections were identified across all eight databases, although the specific concepts and magnitude of imbalance varied. For example, acute bronchitis had an SMD of 0·41 in THIN Belgium, compared with 0·28 in THIN Spain and 0·16 in THIN Italy. Similarly, cough was imbalanced in six databases, with SMDs ranging from 0·12 in THIN Italy to 0·40 in CPRD GOLD. Other respiratory-related categories included asthma-related conditions (SMD range: 0·10–0·20), with imbalanced concepts identified in five databases, and pleural effusion (0·11–0·15), identified in three databases. Haemoptysis (0·18–0·27) was identified in CPRD GOLD and SIDIAP, while solitary lung nodules (SMD 0·24) were identified only in SIDIAP.

Among non-respiratory categories, gastrointestinal symptoms (SMD range: 0·10-0·28) were represented across all eight databases, encompassing concepts such as constipation, nausea and vomiting, gastritis and gastro-oesophageal reflux disease. Anaemia-related concepts (0·10-0·21), including iron deficiency anaemia, were imbalanced and more common in cancer cases in six databases, while concepts relating to chest pain (0·11–0·26) and back pain (0·11–0·25) were identified in five databases. Other imbalanced concepts included sleep disorders (0·12–0·29), identified in three databases, and anxiety or depression (0·11–0·17), identified in four databases. Cardiovascular-related concepts were also more frequently recorded among cases than matched controls in several databases. Heart failure had an SMD of 0·11 in THIN Belgium and 0·16 in DA Germany, while atrial arrhythmia had an SMD of 0·13 in DA Germany and 0·16 in EstBB as well as Atrial fibrillation was more common in cases in THIN Italy (SMD 0·12). Detailed concept-level SMDs and corresponding percentages of patients with each recorded concept among cases and controls are provided by database in **Supplementary Table S3**.

During the observation window more than 365 days before the index date, 111 clinical concepts were imbalanced (SMD ≥0·1) across the eight databases, representing 62 unique clinical concepts. These were predominantly grouped into categories relating to respiratory, cardiovascular and metabolic conditions, with the distribution and magnitude of imbalances again varying across databases.

Respiratory-related conditions were again frequently represented among the imbalanced concepts, particularly those grouped under chronic obstructive pulmonary disease (COPD; SMD range: 0·10–0·56), with at least one concept with SMD ≥0·1 in all eight databases. Chronic obstructive lung disease demonstrated some of the largest imbalances, with an SMD of 0·56 in DA Germany, 0·48 in THIN Belgium and 0·39 in CPRD GOLD. Other COPD-related concepts included chronic bronchitis, pulmonary emphysema and acute exacerbations of chronic obstructive airways disease. Asthma-related concepts (SMD range: 0·10–0·21) were also more common in cancer cases in four databases.

Nicotine-related diagnoses, including nicotine dependence, tobacco dependence syndrome and harmful patterns of nicotine use (SMD range: 0·15–0·38), were imbalanced in three databases. The largest imbalances were observed for nicotine dependence in SIDIAP (SMD 0·38), harmful patterns of nicotine use in DA Germany (0·37) and tobacco dependence syndrome in THIN Spain (0·37).

Alcohol-related diagnoses, including alcohol abuse and dependence (0·11–0·16), were also imbalanced in three databases: DA Germany, SIDIAP and THIN Spain.

Among cardiovascular and metabolic conditions, peripheral vascular disease-related concepts (SMD range: 0·10–0·30) were imbalanced in six databases, with the largest imbalance observed for peripheral vascular disease in DA Germany (SMD 0·30). Hyperlipidaemia-related concepts (0·11–0·22) were imbalanced in five databases, while ischaemic heart disease-related concepts (0·11–0·26) were imbalanced in four databases, with the largest imbalance observed for chronic ischaemic heart disease in DA Germany (SMD 0·26). Hypertension-related concepts (0·11–0·34) were imbalanced in four databases, with the largest imbalance observed for essential hypertension in DA Germany (SMD 0·34). Other imbalanced concepts included those relating to arteriosclerosis (0·11–0·19), diabetes (0·15–0·21), gout (0·11–0·13) and chronic kidney disease (SMD 0·12).

Additional imbalanced concepts included primary malignant neoplasms of the bladder and larynx in SIDIAP, adenocarcinoma of the prostate in EstBB, and metastatic malignant neoplasm in DA Germany (SMD range: 0·10–0·14). Detailed concept-level SMDs and corresponding percentages of patients with each recorded concept among cases and controls are provided by database in **Supplementary Table S4**.

## Discussion

In this multinational study of over 160,000 patients with lung cancer across eight European healthcare databases, respiratory symptoms and infections were prominent during the 365 to 31 days before diagnosis, while chronic respiratory, cardiovascular and metabolic conditions showed imbalances more than 365 days before diagnosis. Several clinical concepts were imbalanced across multiple databases, although their occurrence and magnitude varied, highlighting both similarities and differences in recorded clinical information across European healthcare settings.

Our findings relating to respiratory symptoms are consistent with previous studies describing the clinical presentation preceding lung cancer diagnosis. Okoli *et al* (2018) identified haemoptysis, dyspnoea, cough, and chest pain as symptoms associated with lung cancer, with haemoptysis demonstrating the greatest diagnostics value followed by, dyspnoea and cough.(7) These findings are reflected in clinical guidance such as recommendations from the UK’s National Institute for Health and Care Excellence (NICE) guidance, which recommends urgent referral for suspected cancer when people aged over 40 presenting with unexplained haemoptysis. NICE also recommends an urgent chest X-ray for people aged 40 years and older presenting with combinations of unexplained symptoms, including cough, dyspnoea and chest pain, or with one of these symptoms and a history of smoking. However, an urgent chest X-ray is also considered for those presenting with persistent or recurrent chest infections.(23)

Beyond respiratory-related findings, our study identified imbalances across a broader range of recorded clinical concepts, including back pain, anaemia, gastro-oesophageal reflux disease and psychological conditions. This is consistent with findings from Zakkak *et al*. (2024), who demonstrated that cancer presentations can encompass a broad range of symptoms rather than being dominated by a single symptom, with variation in symptom signatures across cancer sites.(8) Similarly, a US case-control study using electronic health records identified non respiratory symptoms including back pain, bone pain, weight loss and fatigue as features associated with lung cancer.(9) Unlike these studies, which examined symptoms at presentation or predefined symptoms informed by existing literature, our data-driven approach systematically evaluated all clinical concepts. This enabled the characterisation of clinical features extending beyond traditionally recognised symptoms of lung cancer. However, our observed imbalances may reflect underlying comorbidities or differences in healthcare utilisation and recording practices, rather than necessarily representing early manifestations of undiagnosed cancer.(11)

The presence of chronic respiratory and cardiovascular-related concepts across both observation windows suggests that differences in recorded clinical characteristics between patients with lung cancer and matched controls are not restricted to the period immediately preceding diagnosis. COPD-related concepts were particularly prominent more than 365 days before diagnosis, alongside cardiovascular and metabolic conditions, including ischaemic heart disease, peripheral vascular disease, hypertension and type 2 diabetes. These findings may reflect a greater burden of pre-existing comorbidities among patients subsequently diagnosed with lung cancer, potentially influenced by shared determinants such as smoking.(24) Supporting this interpretation, Zhang *et al*. (2024) reported a bidirectional observational association between cardiovascular disease and lung cancer, with the association between pre-existing cardiovascular disease and subsequent lung cancer particularly evident among current and former smokers.(25) Additionally, previous studies examining metabolic conditions and lung cancer risk have reported inconsistent findings for observational and genetic studies.(26–28) Together, these findings highlight the complexity of the relationships between chronic comorbidities and lung cancer.

The federated analytical approach of this work enabled the comparisons across different populations and healthcare settings. Despite these differences, several individual clinical concepts were imbalanced across multiple databases however the magnitude of imbalances varied. Despite this, some concepts were imbalanced in only one or a few databases. These differences may reflect variation in underlying population characteristics, healthcare utilisation, and clinical coding practices and completeness of routinely healthcare data. Consequently, cross-database variation should not necessarily be interpreted as differences in the underlying prevalence of clinical features.

This study has several strengths, including its large sample size, the inclusion of age- and sex-matched controls, and the application of a standardised, data-driven analytical approach across eight European healthcare databases spanning seven countries. Harmonisation to the OMOP Common Data Model enabled the same analytical framework to be applied across different healthcare settings, facilitating comparisons of recorded clinical concepts before lung cancer diagnosis. Unlike studies restricted to predefined symptoms or conditions (8), our approach systematically evaluated all clinical concepts recorded in the OMOP Condition domain, allowing the identification of imbalances across a broad range of recorded diagnoses and symptoms. The inclusion of matched controls enabled differences in recorded clinical concepts between patients with lung cancer and individuals without lung cancer to be characterised.

Several limitations should be considered when interpreting our findings. First, differences in data availability, completeness and coding practices across databases may have influenced the recorded clinical concepts and their observed imbalances. The analysis was restricted to the OMOP Condition domain; consequently, relevant clinical features recorded in other domains, such as fatigue, weight-related findings or hoarseness, were not captured in this study. Furthermore, clinical concepts were evaluated individually rather than combined into broader phenotypes. Therefore, the same clinical presentations may therefore be distributed across multiple related concepts, potentially reducing the observed imbalance for any single concept. Cancer ascertainment may also have differed across databases, particularly where linkage to national cancer registries or secondary care was unavailable, potentially resulting in differences in diagnosis date of lung cancer cases. Consequently, some clinical concepts recorded during or after diagnostic investigations may have been captured within the pre-diagnostic observation window, despite excluding the 30 days immediately preceding the recorded diagnosis date, potentially influencing the observed imbalances.(29, 30)The selection of matched controls and differences in healthcare utilisation may also have influenced the findings.

Furthermore, residual differences in smoking-related conditions, comorbidity and healthcare utilisation may have contributed to the observed imbalances. Individuals with undiagnosed lung cancer may have had more frequent healthcare contact before diagnosis, increasing opportunities for clinical concepts to be recorded. However, matching on healthcare utilisation could also have introduced overmatching attenuating differences. Finally, although the 30 days immediately preceding the index date were excluded from the more recent observation window, clinical investigations associated with the diagnostic process may have occurred earlier. Consequently, some of the observed imbalances may reflect increased clinical investigations and recording during the diagnostic pathway, rather than clinical features preceding the onset of diagnostic investigations.

Our findings may inform future research into the earlier recognition of lung cancer. While established respiratory symptoms are already incorporated into clinical guidance for the investigation of suspected lung cancer (23), our results highlight a broader range of clinical features recorded before diagnosis. With lung cancer screening programmes already in place or being introduced across difference countries (10), further research could investigate whether combinations and temporal patterns of these features, alongside established risk factors, could help identify clinical phenotypes associated with lung cancer diagnosis and inform risk stratification for screening using real world data. This may offer opportunities to investigate whether these clinical features could support after further validation the identification of individuals who may benefit from screening or further diagnostic assessment across different European healthcare settings.

## Conclusion

This study demonstrates the potential of European, OMOP-mapped real-world data to characterise a broad range of clinical features recorded before lung cancer diagnosis, including non-respiratory features beyond established respiratory symptoms. While several clinical features were identified across multiple databases, variation in their occurrence and magnitude of imbalance highlights differences in recorded clinical information across European healthcare settings. These findings provide a foundation for further research into the potential role of these features in supporting earlier recognition of lung cancer.

## Author contributions

DPA, EHT and DN conceptualised the study. AD and WYM carried out data standardisation, harmonisation and data quality assessment for CPRD GOLD data. DN and EJR wrote the analytical code for the study. EJR, ARS, DPA, EHT, and DN wrote the first draft of the manuscript. EHT led the project management of the study. DPA acquired funding. ARS and DPA reviewed the clinical phenotypes used for this study. All authors were involved in the interpretation of the results, critically reviewed the final manuscript, and gave consent for publication.

## Declaration of interests

Professor Daniel Prieto-Alhambra’s research group from the University of Oxford has received research grants from the European Medicines Agency, from the Innovative Medicines Initiative, from Gilead Science, from Theramex and from UCB Biopharma. All other authors declare no conflicts of interest.

## Data sharing

### CPRD GOLD

This study is based in part on data from the Clinical Practice Research Datalink (CPRD) GOLD, released in July 2023 (https://doi.org/10.48329/yc4c-3471), and obtained under license from the UK

Medicines and Healthcare products Regulatory Agency. The data is provided by patients and collected by the NHS as part of their care and support. The interpretation and conclusions contained in this study are those of the author/s alone. Patient level data used in this study were obtained through an approved application to the CPRD (protocol number 24_004724) and are only available following an approval process to safeguard the confidentiality of patient data. Details on how to apply for data access can be found at https://cprd.com/data-access. Individual patient consent was not required, as CPRD GOLD data are de-identified and provided under ethical approval from the UK Health Research Authority (HRA) and the NHS Health and Social Care Research Ethics Committee.

### THIN ®

THIN – The health Improvement Network – A Cegedim Propriety database containing data from Spain, Italy, Romania and Belgium was provided by Cegedim to the University of Oxford. The research study protocol was approved by European THIN Scientific Review committee (protocol number 2024-08).

The data collected comprise demographic and medical information, including findings from physical examinations, diagnoses, medication prescriptions, procedures and tests performed or prescribed during the visit, as well as test results. The THIN® database is widely validated for epidemiological research.

### SIDIAP

The use of Sistema d’Informació per al Desenvolupament de la Investigació en Atenció Primària data (SIDIAP) for this study was approved by the Scientific Comittee and the Clinical Research Ethics Committee of the IDIAP Jordi Gol (project code: 24/001-P). Individual patient consent was not required for SIDIAP as data is pseudonymised.

### DA Germany

IQVIA Disease Analyzer (DA) Germany is a database of de-identified electronic medical records from specialised and general primary practices (GP) in Germany since 1992.(18) This dataset encompasses approximately 3% of all outpatient practices within Germany, ensuring a substantial representation of the national healthcare landscape. The sampling methods used for practice selection, taking into account physician’s demographics, specialty focus, community size category and federal state location, were instrumental in constructing a database that accurately mirrors the diverse spectrum of healthcare providers in the country. Consequently, data within IQVIA DA Germany database has been demonstrated to be representative of general and specialised practices throughout Germany.

### Estonian Biobank

The use of Estonian Biobank data by University of Tartu was approved by Estonian Committee on Bioethics and Human Research (1.1-12/159).

## Data Availability

All data produced are available online at: https://optima.hzdr.de/shiny-public/app/lung-cancer-characterisation

## Acknowledgments

We thank Dr Torsten Blum (Helios Gesundheit) for his clinical expertise in lung cancer, and for his valuable assistance with disease phenotyping.

## Funding

This activity under OPTIMA has received funding from the Innovative Medicines Initiative 2 (IMI2) Joint Undertaking under grant agreement No. 101034347. IMI2 receives support from the European Union’s Horizon 2020 research and innovation programme and European Federation of Pharmaceutical Industries and Associations (EFPIA). The sponsors of the study did not have any involvement in the design and conduct of the study; collection, management, analysis, and interpretation of the data; preparation, review, or approval of the manuscript; and decision to submit the manuscript for publication. The views communicated within are those of OPTIMA. Neither the IMI nor the European Union, EFPIA, or any Associated Partners are responsible for any use that may be made of the information contained herein. Additionally, there was partial support from the Oxford NIHR Biomedical Research Centre. The first and last author had full access to all the aggregated data in the study and had final responsibility for the decision to submit for publication.

## Abbreviations

COPD: Chronic obstructive pulmonary disease
SMD: standardized mean difference
THIN: The Health Improvement Network
CPRD: Clinical Practice Research Datalink
SIDIAP: The Information System for Research in Primary Care
EstBB: Estonian Biobank

## Notes

### Author Declarations

CPRD GOLD: This study is based in part on data from the Clinical Practice Research Datalink (CPRD) GOLD, released in July 2023 (https://doi.org/10.48329/yc4c-3471), and obtained under license from the UK Medicines and Healthcare products Regulatory Agency. The data is provided by patients and collected by the NHS as part of their care and support. The interpretation and conclusions contained in this study are those of the author/s alone. Patient level data used in this study were obtained through an approved application to the CPRD (protocol number 24_004724) and are only available following an approval process to safeguard the confidentiality of patient data. Details on how to apply for data access can be found at https://cprd.com/data-access. Individual patient consent was not required, as CPRD GOLD data are de-identified and provided under ethical approval from the UK Health Research Authority (HRA) and the NHS Health and Social Care Research Ethics Committee. THIN®: THIN - The health Improvement Network - A Cegedim Propriety database containing data from Spain, Italy, Romania and Belgium was provided by Cegedim to the University of Oxford. The research study protocol was approved by European THIN Scientific Review committee (protocol number 2024-08). The data collected comprise demographic and medical information, including findings from physical examinations, diagnoses, medication prescriptions, procedures and tests performed or prescribed during the visit, as well as test results. The THIN® database is widely validated for epidemiological research. SIDIAP: The use of Sistema d'Informació per al Desenvolupament de la Investigació en Atenció Primària data (SIDIAP) for this study was approved by the Scientific Comittee and the Clinical Research Ethics Committee of the IDIAP Jordi Gol (project code: 24/001-P). Individual patient consent was not required for SIDIAP as data is pseudonymised. DA Germany: IQVIA Disease Analyzer (DA) Germany is a database of de-identified electronic medical records from specialised and general primary practices (GP) in Germany since 1992.(18) This dataset encompasses approximately 3% of all outpatient practices within Germany, ensuring a substantial representation of the national healthcare landscape. The sampling methods used for practice selection, taking into account physician's demographics, specialty focus, community size category and federal state location, were instrumental in constructing a database that accurately mirrors the diverse spectrum of healthcare providers in the country. Consequently, data within IQVIA DA Germany database has been demonstrated to be representative of general and specialised practices throughout Germany. Estonian Biobank: The use of Estonian Biobank data by University of Tartu was approved by Estonian Committee on Bioethics and Human Research (1.1-12/159).

## References

1. Leiter A, Veluswamy RR, Wisnivesky JP. The global burden of lung cancer: current status and future trends. Nat Rev Clin Oncol. 2023;20(9):624–39.

2. Bray F, Laversanne M, Sung H, Ferlay J, Siegel RL, Soerjomataram I, et al. Global cancer statistics 2022: GLOBOCAN estimates of incidence and mortality worldwide for 36 cancers in 185 countries. CA Cancer J Clin. 2024;74(3):229–63.

3. Sung H, Ferlay J, Siegel RL, Laversanne M, Soerjomataram I, Jemal A, et al. Global Cancer Statistics 2020: GLOBOCAN Estimates of Incidence and Mortality Worldwide for 36 Cancers in 185 Countries. CA Cancer J Clin. 2021;71(3):209–49.

4. McPhail S, Johnson S, Greenberg D, Peake M, Rous B. Stage at diagnosis and early mortality from cancer in England. Br J Cancer. 2015;112 Suppl 1(Suppl 1):S108–15.

5. Koo MM, Swann R, McPhail S, Abel GA, Elliss-Brookes L, Rubin GP, et al. Presenting symptoms of cancer and stage at diagnosis: evidence from a cross-sectional, population-based study. Lancet Oncol. 2020;21(1):73–9.

6. Corby G, Barclay NL, Tan EH, Burn E, Delmestri A, Duarte-Salles T, et al. Incidence, prevalence, and survival of lung cancer in the United Kingdom from 2000-2021: a population-based cohort study. Transl Lung Cancer Res. 2024;13(9):2187–201.

7. Okoli GN, Kostopoulou O, Delaney BC. Is symptom-based diagnosis of lung cancer possible? A systematic review and meta-analysis of symptomatic lung cancer prior to diagnosis for comparison with real-time data from routine general practice. PLoS One. 2018;13(11):e0207686.

8. Zakkak N, Barclay ME, Swann R, McPhail S, Rubin G, Abel GA, et al. The presenting symptom signatures of incident cancer: evidence from the English 2018 National Cancer Diagnosis Audit. Br J Cancer. 2024;130(2):297–307.

9. Prado MG, Kessler LG, Au MA, Burkhardt HA, Zigman Suchsland M, Kowalski L, et al. Symptoms and signs of lung cancer prior to diagnosis: case–control study using electronic health records from ambulatory care within a large US-based tertiary care centre. BMJ Open. 2023;13(4):e068832.

10. Jongebloed H, Gao L, Yong H-H, Livingston PM, White VM, Gartner CE, et al. The landscape of lung cancer screening globally: a comparison of established programs and estimates of eligibility to participate. The Lancet Regional Health–Western Pacific. 2026;70.

11. White B, Renzi C, Rafiq M, Abel GA, Jensen H, Lyratzopoulos G. Does changing healthcare use signal opportunities for earlier detection of cancer? A review of studies using information from electronic patient records. Cancer epidemiology. 2022;76:102072.

12. Szatkowski L, Lewis S, McNeill A, Coleman T. Is smoking status routinely recorded when patients register with a new GP? Family practice. 2010;27(6):673–5.

13. Ozanne EM, O’connell A, Bouzan C, Bosinoff P, Rourke T, Dowd D, et al. Bias in the reporting of family history: implications for clinical care. Journal of genetic counseling. 2012;21(4):547–56.

14. Blak BT, Thompson M, Dattani H, Bourke A. Generalisability of The Health Improvement Network (THIN) database: demographics, chronic disease prevalence and mortality rates. Informatics in primary care. 2011;19(4).

15. Sanchez-Santos MT, Axson EL, Dedman D, Delmestri A. Data Resource Profile Update: CPRD GOLD. International Journal of Epidemiology. 2025;54(4).

16. Recalde M, Rodríguez C, Burn E, Far M, García D, Carrere-Molina J, et al. Data Resource Profile: The Information System for Research in Primary Care (SIDIAP). Int J Epidemiol. 2022;51(6):e324–e36.

17. Leitsalu L, Haller T, Esko T, Tammesoo M-L, Alavere H, Snieder H, et al. Cohort Profile: Estonian Biobank of the Estonian Genome Center, University of Tartu. International Journal of Epidemiology. 2014;44(4):1137–47.

18. Rathmann W, Bongaerts B, Carius HJ, Kruppert S, Kostev K. Basic characteristics and representativeness of the German Disease Analyzer database Int J Clin Pharmacol Ther. 2018;56(10):459–66.

19. Voss EA, Makadia R, Matcho A, Ma Q, Knoll C, Schuemie M, et al. Feasibility and utility of applications of the common data model to multiple, disparate observational health databases. J Am Med Inform Assoc. 2015;22(3):553–64.

20. Edward Burn, Marti Catala, Xihang Chen, Marta Alcalde-Herraiz, Nuria Mercade-Besora, Prats-Uribe A. PhenotypeR: Assess Study Cohorts Using a Common Data Model 2025 [R package version 0.2.0:[Available from: https://ohdsi.github.io/PhenotypeR/.

21. Austin PC. Balance diagnostics for comparing the distribution of baseline covariates between treatment groups in propensity-score matched samples. Statistics in medicine. 2009;28(25):3083–107.

22. Marti Catala, Yuchen Guo, Kim Lopez-Guell, Edward Burn, Nuria Mercade-Besora, Alcalde M. CohortCharacteristics: Summarise and Visualise Characteristics of Patients in the OMOP CDM 2025 [R package version 1.1.0:[Available from: https://darwin-eu.github.io/CohortCharacteristics/.

23. National Institute for Health and Care Excellence. Suspected cancer: recognition and referral. NICE guideline. National Institute for Health and Care Excellence; 2015 23 June 2015. Report No.: NG12.

24. Koene RJ, Prizment AE, Blaes A, Konety SH. Shared risk factors in cardiovascular disease and cancer. Circulation. 2016;133(11):1104–14.

25. Zhang BS, Liu PL, Shi PS, He PH, Shen MQ, Wang PH, et al. Bidirectional association between cardiovascular disease and lung cancer in a prospective cohort study. Journal of Thoracic Oncology. 2024;19(1):80–93.

26. Li M, Cao S-M, Dimou N, Wu L, Li J-B, Yang J. Association of Metabolic Syndrome With Risk of Lung Cancer: A Population-Based Prospective Cohort Study. CHEST. 2024;165(1):213–23.

27. Qiao L, Ma D, Lv H, Shi D, Fei M, Chen Y, et al. Metabolic syndrome and the incidence of lung cancer: a meta-analysis of cohort studies. Diabetol Metab Syndr. 2020;12:95.

28. Wang Q, Li J, Qiao H, Zhang Y, Xu Y, Chen R, et al. Metabolic syndrome and cancer risk: A bidirectional two-sample Mendelian randomization study. Experimental Gerontology. 2025;207:112802.

29. Whitfield E, White B, Barclay ME, Rafiq M, Renzi C, Rous B, et al. Differences in recording of cancer diagnosis between datasets in England: A population-based study of linked cancer registration, hospital, and primary care data. Cancer Epidemiology. 2025;94:102703.

30. Chaplin AB, Archangelidi O, Hagberg KW, Neasham D, Kafatos G. Comparison of epidemiological estimates for 19 cancer types using electronic health record databases in England: an analysis of CPRD aurum and CPRD GOLD Databases with linked hospital episode statistics and cancer registry data. Clinical Epidemiology. 2025:1025–38.

