## Supplementary for "Pre-diagnostic characteristics of patients with lung cancer in Europe: a multinational case-control study"

### Supplementary Information

#### Table S1: Study period for each data partner contributing to study

| Database name | Country | Persons in the database | Number of observation periods | Study Start Date | OMOP CDM vocabulary version | Database CDM Version | Database Description |
| --- | --- | --- | --- | --- | --- | --- | --- |
| CPRD GOLD | United Kingdom | 17267137 | 17267137 | 2003-01-01 | v5.0 31-AUG-23 | 5.4 | The Clinical Practice Research Datalink (CPRD) GOLD is a database of anonymised electronic health records (EHR) from General Practitioner (GP) clinics in the UK. |
| EstBB | Estonia | 211725 | 211725 | 2013-01-01 | v5.0 31-AUG-23 | 5.4 | NA |
| DA Germany | Germany | 44021040 | 44021040 | 2003-01-01 | v5.0 29-FEB-24 | v5.3.1 | German DA dataset contains office visits, prescribed medications and vaccinations, test results, procedures and diagnosis (ICD10). |
| SIDIAP | Spain | 8553325 | 8553325 | 2006-01-01 | v5.0 31-MAY-23 | v5.3 | Information System for the Development of Research in Primary Care |
| THIN Belgium | Belgium | 2023580 | 2019256 | 2011-01-01 | v5.0 09-SEP-22 | 5.3.1 | Cegedim THIN (BE) database |
| THIN Spain | Spain | 1896031 | 1896031 | 2015-01-01 | v5.0 09-SEP-22 | 5.3.1 | Cegedim THIN (ES) database |
| THIN Italy | Italy | 1225836 | 1225812 | 2011-01-01 | v5.0 09-SEP-22 | 5.3.1 | Cegedim THIN (IT) database |
| THIN Romania | Romania | 1135795 | 1135785 | 2014-01-01 | v5.0 09-SEP-22 | 5.3.1 | Cegedim THIN (RO) database |

**Table S2: lung cancer clinical code list**

| CONCEPT_ID | CONCEPT_NAME | CONCEPT_CODE | VOCABULARY_ID |
| --- | --- | --- | --- |
| 4094874 | Malignant neoplasm of cartilage of trachea | 187853005 | SNOMED |
| 37110034 | Malignant neoplasm of right upper lobe of lung | 724060008 | SNOMED |
| 442139 | Primary malignant neoplasm of bronchus | 93734005 | SNOMED |
| 4246126 | Primary malignant neoplasm of left upper lobe of lung | 93865007 | SNOMED |
| 37110031 | Malignant neoplasm of lower lobe of right lung | 724056005 | SNOMED |
| 37110033 | Malignant neoplasm of lower lobe of left lung | 724059003 | SNOMED |
| 44504990 | Neoplasm, malignant of upper lobe, lung | 8000/3-C34.1 | ICDO3 |
| 4089756 | Malignant neoplasm of lower lobe of lung | 187870002 | SNOMED |
| 4089754 | Malignant neoplasm of middle lobe of lung | 187866005 | SNOMED |
| 4246805 | Primary malignant neoplasm of bronchus of right upper lobe | 93733004 | SNOMED |
| 4246027 | Primary malignant neoplasm of bronchus of left upper lobe | 93730001 | SNOMED |
| 4246148 | Primary malignant neoplasm of right lower lobe of lung | 93991009 | SNOMED |
| 257503 | Primary malignant neoplasm of main bronchus | 93882009 | SNOMED |
| 619299 | Primary malignant neoplasm of left lung | 890528009 | SNOMED |
| 4312567 | Primary malignant neoplasm of upper lobe of right lung | 93993007 | SNOMED |
| 44499479 | Neoplasm, malignant of middle lobe, lung | 8000/3-C34.2 | ICDO3 |
| 45769098 | Primary malignant epithelial neoplasm of trachea | 707674000 | SNOMED |
| 4247727 | Primary malignant neoplasm of bronchus of right lower lobe | 93731002 | SNOMED |
| 4157454 | Primary malignant neoplasm of lower lobe, bronchus or lung | 372110008 | SNOMED |
| 4095449 | Malignant neoplasm of mucosa of trachea | 187854004 | SNOMED |
| 258369 | Primary malignant neoplasm of lung | 93880001 | SNOMED |
| 433973 | Primary malignant neoplasm of bronchus of left lower lobe | 93729006 | SNOMED |
| 4246121 | Primary malignant neoplasm of hilus of lung | 93827000 | SNOMED |
| 4151250 | Malignant neoplasm of upper lobe, bronchus or lung | 269464000 | SNOMED |
| 258375 | Overlapping malignant neoplasm of bronchus and lung | 109371002 | SNOMED |
| 601155 | Primary malignant neoplasm of right main bronchus | 3.54731E+14 | SNOMED |
| 4311501 | Primary malignant neoplasm of right middle lobe of lung | 93992002 | SNOMED |
| 619301 | Bilateral primary malignant neoplasm of lungs | 890534002 | SNOMED |
| 601154 | Primary malignant neoplasm of left main bronchus | 3.54721E+14 | SNOMED |
| 619300 | Primary malignant neoplasm of right lung | 890529001 | SNOMED |
| 4334322 | Malignant neoplasm of lower respiratory tract | 430621000 | SNOMED |

| | | | |
|---|---|---|---|
| 36530340 | Neoplasm, malignant of overlapping lesion of lung | 8000/3-C34.8 | ICDO3 |
| 4092216 | Malignant neoplasm of upper lobe of lung | 187862007 | SNOMED |
| 44504994 | Neoplasm, malignant of lower lobe, lung | 8000/3-C34.3 | ICDO3 |
| 37110032 | Malignant neoplasm of upper lobe of left lung | 724058006 | SNOMED |
| 4246804 | Primary malignant neoplasm of bronchus of right middle lobe | 93732009 | SNOMED |
| 35610239 | Malignant neoplasm of bronchus or lung | 1.09088E+15 | SNOMED |
| 432262 | Primary malignant neoplasm of trachea | 94104001 | SNOMED |
| 4247832 | Primary malignant neoplasm of lower lobe of left lung | 93864006 | SNOMED |
| 36531819 | Squamous cell carcinoma, NOS, of overlapping lesion of lung | 8070/3-C34.8 | ICDO3 |
| 36565274 | Mucoepidermoid carcinoma of main bronchus | 8430/3-C34.0 | ICDO3 |
| 36561810 | Bronchiolo-alveolar carcinoma, non-mucinous of main bronchus | 8252/3-C34.0 | ICDO3 |
| 44505029 | Mucinous cystadenocarcinoma, NOS, of lung, NOS | 8470/3-C34.9 | ICDO3 |
| 36525101 | Epithelioma, malignant of overlapping lesion of lung | 8011/3-C34.8 | ICDO3 |
| 44502238 | Mucoepidermoid carcinoma of upper lobe, lung | 8430/3-C34.1 | ICDO3 |
| 44501926 | Pleomorphic carcinoma of upper lobe, lung | 8022/3-C34.1 | ICDO3 |
| 36527609 | Adenocarcinoma with cartilaginous and osseous metaplasia of lower lobe, lung | 8571/3-C34.3 | ICDO3 |
| 44499889 | Adenocarcinoma of lung, mixed mucinous and non-mucinous of lower lobe, lung | 8254/3-C34.3 | ICDO3 |
| 36539223 | Polygonal cell carcinoma of middle lobe, lung | 8034/3-C34.2 | ICDO3 |
| 44500629 | Carcinoma, NOS, of middle lobe, lung | 8010/3-C34.2 | ICDO3 |
| 36563697 | Carcinoma simplex of overlapping lesion of lung | 8231/3-C34.8 | ICDO3 |
| 44502676 | Carcinoma, NOS, of upper lobe, lung | 8010/3-C34.1 | ICDO3 |
| 36530344 | Mucoepidermoid carcinoma of overlapping lesion of lung | 8430/3-C34.8 | ICDO3 |
| 36521617 | Adenocarcinoma with squamous metaplasia of lung, NOS | 8570/3-C34.9 | ICDO3 |
| 36536126 | Carcinoma simplex of upper lobe, lung | 8231/3-C34.1 | ICDO3 |
| 36563281 | Carcinoma, anaplastic, NOS, of trachea | 8021/3-C33.9 | ICDO3 |
| 46272955 | Primary clear cell adenocarcinoma of lung | 711414003 | SNOMED |
| 44500712 | Combined small cell carcinoma of lower lobe, lung | 8045/3-C34.3 | ICDO3 |
| 36537460 | Mixed cell adenocarcinoma of overlapping lesion of lung | 8323/3-C34.8 | ICDO3 |
| 44500730 | Papillary adenocarcinoma, NOS, of main bronchus | 8260/3-C34.0 | ICDO3 |
| 36558400 | Hepatoid adenocarcinoma of overlapping lesion of lung | 8576/3-C34.8 | ICDO3 |
| 4177112 | Malignant tumor of trachea | 363432004 | SNOMED |
| 42512752 | Micropapillary carcinoma, NOS, of upper lobe, lung | 8265/3-C34.1 | ICDO3 |
| 36547678 | Cribriform carcinoma, NOS, of main bronchus | 8201/3-C34.0 | ICDO3 |

| | | | |
|---|---|---|---|
| 45768869 | Primary adenosquamous carcinoma of trachea | 707393007 | SNOMED |
| 44500303 | Mucin-producing adenocarcinoma of middle lobe, lung | 8481/3-C34.2 | ICDO3 |
| 36560457 | Basal cell adenocarcinoma of main bronchus | 8147/3-C34.0 | ICDO3 |
| 36552086 | Adenocarcinoma with squamous metaplasia of middle lobe, lung | 8570/3-C34.2 | ICDO3 |
| 40492938 | Carcinoma of lung | 448993007 | SNOMED |
| 4110591 | Small cell carcinoma of lung | 254632001 | SNOMED |
| 45768922 | Primary pleomorphic carcinoma of lung | 707458004 | SNOMED |
| 36530898 | Adenocarcinoid tumor of middle lobe, lung | 8245/3-C34.2 | ICDO3 |
| 36565111 | Carcinoma, anaplastic, NOS, of main bronchus | 8021/3-C34.0 | ICDO3 |
| 42511673 | Minimally invasive adenocarcinoma, non-mucinous of overlapping lesion of lung | 8256/3-C34.8 | ICDO3 |
| 44501795 | Adenocarcinoma with mixed subtypes of main bronchus | 8255/3-C34.0 | ICDO3 |
| 36534932 | Basal cell adenocarcinoma of lung, NOS | 8147/3-C34.9 | ICDO3 |
| 36531120 | Adenoid cystic carcinoma of overlapping lesion of lung | 8200/3-C34.8 | ICDO3 |
| 36554642 | Squamous cell carcinoma, microinvasive of lung, NOS | 8076/3-C34.9 | ICDO3 |
| 42511853 | Minimally invasive adenocarcinoma, non-mucinous of upper lobe, lung | 8256/3-C34.1 | ICDO3 |
| 45768919 | Primary basaloid squamous cell carcinoma of lung | 707454002 | SNOMED |
| 44502427 | Small cell carcinoma, NOS, of upper lobe, lung | 8041/3-C34.1 | ICDO3 |
| 42512326 | Fetal adenocarcinoma of lower lobe, lung | 8333/3-C34.3 | ICDO3 |
| 44499898 | Medullary carcinoma, NOS, of lower lobe, lung | 8510/3-C34.3 | ICDO3 |
| 36549175 | Scirrhous adenocarcinoma of middle lobe, lung | 8141/3-C34.2 | ICDO3 |
| 36525052 | Scirrhous adenocarcinoma of upper lobe, lung | 8141/3-C34.1 | ICDO3 |
| 36545159 | Bronchiolo-alveolar carcinoma, non-mucinous of trachea | 8252/3-C33.9 | ICDO3 |
| 36539497 | Scirrhous adenocarcinoma of lung, NOS | 8141/3-C34.9 | ICDO3 |
| 36549979 | Adenocarcinoma with cartilaginous and osseous metaplasia of overlapping lesion of lung | 8571/3-C34.8 | ICDO3 |
| 44502961 | Adenosquamous carcinoma of main bronchus | 8560/3-C34.0 | ICDO3 |
| 44499422 | Non-small cell carcinoma of upper lobe, lung | 8046/3-C34.1 | ICDO3 |
| 42512265 | Micropapillary carcinoma, NOS, of lower lobe, lung | 8265/3-C34.3 | ICDO3 |
| 44501438 | Lepidic adenocarcinoma of upper lobe, lung | 8250/3-C34.1 | ICDO3 |
| 45768916 | Primary adenocarcinoma of lung | 707451005 | SNOMED |
| 44501394 | Papillary squamous cell carcinoma of main bronchus | 8052/3-C34.0 | ICDO3 |
| 36546742 | Adenocarcinoid tumor of lower lobe, lung | 8245/3-C34.3 | ICDO3 |
| 36529004 | Adenocarcinoma with squamous metaplasia of main bronchus | 8570/3-C34.0 | ICDO3 |
| 44499508 | Clear cell adenocarcinoma, NOS, of main bronchus | 8310/3-C34.0 | ICDO3 |
| 4162252 | Carcinoma of upper lobe, bronchus or lung | 372136001 | SNOMED |
| 36523265 | Basal cell adenocarcinoma of middle lobe, lung | 8147/3-C34.2 | ICDO3 |

| | | | |
| --- | --- | --- | --- |
| 44499866 | Pleomorphic carcinoma of lower lobe, lung | 8022/3-C34.3 | ICDO3 |
| 36565633 | Lepidic adenocarcinoma of main bronchus | 8250/3-C34.0 | ICDO3 |
| 42512505 | Micropapillary carcinoma, NOS, of lung, NOS | 8265/3-C34.9 | ICDO3 |
| 443388 | Malignant tumor of lung | 363358000 | SNOMED |
| 36550225 | Epithelial-myoepithelial carcinoma of middle lobe, lung | 8562/3-C34.2 | ICDO3 |
| 45769034 | Primary mucinous cystadenocarcinoma of lung | 707595001 | SNOMED |
| 36552502 | Epithelial-myoepithelial carcinoma of main bronchus | 8562/3-C34.0 | ICDO3 |
| 36532368 | Granular cell carcinoma of lung, NOS | 8320/3-C34.9 | ICDO3 |
| 44501794 | Alveolar adenocarcinoma of upper lobe, lung | 8251/3-C34.1 | ICDO3 |
| 45772939 | Primary mucoepidermoid carcinoma of lung | 707465007 | SNOMED |
| 36538432 | Epithelial-myoepithelial carcinoma of overlapping lesion of lung | 8562/3-C34.8 | ICDO3 |
| 36550125 | Small cell carcinoma, fusiform cell of overlapping lesion of lung | 8043/3-C34.8 | ICDO3 |
| 44500969 | Carcinoma, NOS, of trachea | 8010/3-C33.9 | ICDO3 |
| 36556450 | Mucinous adenocarcinoma of overlapping lesion of lung | 8480/3-C34.8 | ICDO3 |
| 36533557 | Myoepithelial carcinoma of main bronchus | 8982/3-C34.0 | ICDO3 |
| 36546410 | Superficial spreading adenocarcinoma of middle lobe, lung | 8143/3-C34.2 | ICDO3 |
| 256646 | Primary malignant neoplasm of middle lobe, bronchus or lung | 372112000 | SNOMED |
| 42512380 | Minimally invasive adenocarcinoma, mucinous of middle lobe, lung | 8257/3-C34.2 | ICDO3 |
| 36556677 | Epithelioma, malignant of lung, NOS | 8011/3-C34.9 | ICDO3 |
| 37116436 | Malignant epithelial neoplasm of bronchus | 733144006 | SNOMED |
| 36530722 | Schneiderian carcinoma of main bronchus | 8121/3-C34.0 | ICDO3 |
| 44505022 | Adenocarcinoma of lung, mucinous of lung, NOS | 8253/3-C34.9 | ICDO3 |
| 44499010 | Squamous cell carcinoma, NOS, of middle lobe, lung | 8070/3-C34.2 | ICDO3 |
| 44503152 | Alveolar adenocarcinoma of middle lobe, lung | 8251/3-C34.2 | ICDO3 |
| 44502334 | Adenocarcinoma of lung, mixed mucinous and non-mucinous of upper lobe, lung | 8254/3-C34.1 | ICDO3 |
| 36529404 | Carcinoma simplex of middle lobe, lung | 8231/3-C34.2 | ICDO3 |
| 44502176 | Papillary adenocarcinoma, NOS, of upper lobe, lung | 8260/3-C34.1 | ICDO3 |
| 36533515 | Papillary carcinoma, NOS, of overlapping lesion of lung | 8050/3-C34.8 | ICDO3 |
| 4208307 | Nonsquamous nonsmall cell neoplasm of lung | 440173001 | SNOMED |
| 44502159 | Small cell carcinoma, NOS, of main bronchus | 8041/3-C34.0 | ICDO3 |
| 36546260 | Carcinoma simplex of lung, NOS | 8231/3-C34.9 | ICDO3 |
| 36528862 | Adenocarcinoma of lung, mucinous of overlapping lesion of lung | 8253/3-C34.8 | ICDO3 |
| 36517902 | Adenocarcinoma of lung, mucinous of main bronchus | 8253/3-C34.0 | ICDO3 |
| 44505013 | Basaloid squamous cell carcinoma of lung, NOS | 8083/3-C34.9 | ICDO3 |

| | | | |
|---|---|---|---|
| 36529938 | Mixed cell adenocarcinoma of lung, NOS | 8323/3-C34.9 | ICDO3 |
| 44501179 | Carcinoma, anaplastic, NOS, of middle lobe, lung | 8021/3-C34.2 | ICDO3 |
| 36561467 | Cloacogenic carcinoma of main bronchus | 8124/3-C34.0 | ICDO3 |
| 36560499 | Glassy cell carcinoma of lower lobe, lung | 8015/3-C34.3 | ICDO3 |
| 44502952 | Mucinous adenocarcinoma of main bronchus | 8480/3-C34.0 | ICDO3 |
| 44505026 | Clear cell adenocarcinoma, NOS, of lung, NOS | 8310/3-C34.9 | ICDO3 |
| 44505021 | Bronchiolo-alveolar carcinoma, non-mucinous of lung, NOS | 8252/3-C34.9 | ICDO3 |
| 42512758 | Fetal adenocarcinoma of upper lobe, lung | 8333/3-C34.1 | ICDO3 |
| 36541699 | Solid carcinoma, NOS, of main bronchus | 8230/3-C34.0 | ICDO3 |
| 36540691 | Basaloid carcinoma of lung, NOS | 8123/3-C34.9 | ICDO3 |
| 36545324 | Epithelial-myoepithelial carcinoma of lower lobe, lung | 8562/3-C34.3 | ICDO3 |
| 44499007 | Papillary carcinoma, NOS, of lower lobe, lung | 8050/3-C34.3 | ICDO3 |
| 42512867 | Minimally invasive adenocarcinoma, mucinous of upper lobe, lung | 8257/3-C34.1 | ICDO3 |
| 36536786 | Glassy cell carcinoma of lung, NOS | 8015/3-C34.9 | ICDO3 |
| 44505010 | Papillary squamous cell carcinoma of lung, NOS | 8052/3-C34.9 | ICDO3 |
| 44504995 | Carcinoma, NOS, of lower lobe, lung | 8010/3-C34.3 | ICDO3 |
| 4162248 | Carcinoma of middle lobe, bronchus or lung | 372113005 | SNOMED |
| 765056 | Malignant carcinoid tumor of lung | 1.23661E+14 | SNOMED |
| 44503018 | Bronchiolo-alveolar carcinoma, non-mucinous of lower lobe, lung | 8252/3-C34.3 | ICDO3 |
| 44499900 | Adenosquamous carcinoma of upper lobe, lung | 8560/3-C34.1 | ICDO3 |
| 44500061 | Solid carcinoma, NOS, of upper lobe, lung | 8230/3-C34.1 | ICDO3 |
| 44502943 | Papillary adenocarcinoma, NOS, of middle lobe, lung | 8260/3-C34.2 | ICDO3 |
| 36538858 | Schneiderian carcinoma of middle lobe, lung | 8121/3-C34.2 | ICDO3 |
| 44500359 | Lepidic adenocarcinoma of lower lobe, lung | 8250/3-C34.3 | ICDO3 |
| 44500356 | Lepidic adenocarcinoma of middle lobe, lung | 8250/3-C34.2 | ICDO3 |
| 4112736 | Adenoid cystic carcinoma of trachea | 254619006 | SNOMED |
| 37111619 | Malignant carcinoid tumor of bronchus | 726653000 | SNOMED |
| 44505038 | Myoepithelial carcinoma of lung, NOS | 8982/3-C34.9 | ICDO3 |
| 45768929 | Primary salivary gland type carcinoma of lung | 707467004 | SNOMED |
| 36542106 | Adenocarcinoma with apocrine metaplasia of upper lobe, lung | 8573/3-C34.1 | ICDO3 |
| 36537690 | Epithelioma, malignant of lower lobe, lung | 8011/3-C34.3 | ICDO3 |
| 36562795 | Granular cell carcinoma of middle lobe, lung | 8320/3-C34.2 | ICDO3 |
| 45768927 | Primary myoepithelial carcinoma of lung | 707464006 | SNOMED |
| 36567972 | Squamous cell carcinoma, microinvasive of main bronchus | 8076/3-C34.0 | ICDO3 |
| 36531433 | Verrucous carcinoma, NOS, of overlapping lesion of lung | 8051/3-C34.8 | ICDO3 |
| 4110705 | Squamous cell carcinoma of lung | 254634000 | SNOMED |
| 44500918 | Large cell carcinoma, NOS, of main bronchus | 8012/3-C34.0 | ICDO3 |
| 36554343 | Adenocarcinoid tumor of lung, NOS | 8245/3-C34.9 | ICDO3 |

| | | | |
|---|---|---|---|
| 36560247 | Combined small cell carcinoma of overlapping lesion of lung | 8045/3-C34.8 | ICDO3 |
| 4247821 | Primary malignant neoplasm of carina | 93739000 | SNOMED |
| 42511979 | Minimally invasive adenocarcinoma, non-mucinous of middle lobe, lung | 8256/3-C34.2 | ICDO3 |
| 44502436 | Basaloid squamous cell carcinoma of main bronchus | 8083/3-C34.0 | ICDO3 |
| 36566204 | Basal cell adenocarcinoma of overlapping lesion of lung | 8147/3-C34.8 | ICDO3 |
| 45768928 | Primary adenoid cystic carcinoma of lung | 707466008 | SNOMED |
| 36546635 | Adenocarcinoma, intestinal type of lung, NOS | 8144/3-C34.9 | ICDO3 |
| 44499963 | Adenocarcinoma, NOS, of trachea | 8140/3-C33.9 | ICDO3 |
| 36520186 | Mucinous cystadenocarcinoma, NOS, of lower lobe, lung | 8470/3-C34.3 | ICDO3 |
| 36519172 | Granular cell carcinoma of upper lobe, lung | 8320/3-C34.1 | ICDO3 |
| 36712708 | Primary adenocarcinoma of upper lobe of left lung | 1.0789E+15 | SNOMED |
| 3181040 | Metastatic lung carcinoma | 3.214E+16 | Nebraska Lexicon |
| 44505001 | Carcinoma, NOS, of lung, NOS | 8010/3-C34.9 | ICDO3 |
| 45768861 | Primary solid carcinoma of trachea | 707384006 | SNOMED |
| 44501061 | Papillary squamous cell carcinoma of lower lobe, lung | 8052/3-C34.3 | ICDO3 |
| 44500201 | Mucinous cystadenocarcinoma, NOS, of upper lobe, lung | 8470/3-C34.1 | ICDO3 |
| 36533051 | Lymphoepithelial carcinoma of lung, NOS | 8082/3-C34.9 | ICDO3 |
| 36539299 | Epithelial-myoepithelial carcinoma of lung, NOS | 8562/3-C34.9 | ICDO3 |
| 4089755 | Malignant neoplasm of lower lobe bronchus | 187869003 | SNOMED |
| 4162250 | Carcinoma of main bronchus | 372120003 | SNOMED |
| 36528414 | Spindle cell carcinoma, NOS, of middle lobe, lung | 8032/3-C34.2 | ICDO3 |
| 44500348 | Squamous cell carcinoma, microinvasive of lower lobe, lung | 8076/3-C34.3 | ICDO3 |
| 4110587 | Malignant tumor of lung parenchyma | 254625005 | SNOMED |
| 44505030 | Mucinous adenocarcinoma of lung, NOS | 8480/3-C34.9 | ICDO3 |
| 36535188 | Lymphoepithelial carcinoma of main bronchus | 8082/3-C34.0 | ICDO3 |
| 261236 | Primary malignant neoplasm of upper lobe, bronchus or lung | 372135002 | SNOMED |
| 36560854 | Cribriform carcinoma, NOS, of lower lobe, lung | 8201/3-C34.3 | ICDO3 |
| 4092217 | Malignant neoplasm of middle lobe, bronchus or lung | 187864008 | SNOMED |
| 44502856 | Spindle cell carcinoma, NOS, of lower lobe, lung | 8032/3-C34.3 | ICDO3 |
| 36534024 | Small cell carcinoma, fusiform cell of lung, NOS | 8043/3-C34.9 | ICDO3 |
| 44501617 | Lymphoepithelial carcinoma of upper lobe, lung | 8082/3-C34.1 | ICDO3 |
| 44502876 | Mucin-producing adenocarcinoma of upper lobe, lung | 8481/3-C34.1 | ICDO3 |
| 42511919 | Adenocarcinoma, intestinal type of upper lobe, lung | 8144/3-C34.1 | ICDO3 |
| 36543613 | Scirrhous adenocarcinoma of trachea | 8141/3-C33.9 | ICDO3 |
| 36555815 | Glassy cell carcinoma of main bronchus | 8015/3-C34.0 | ICDO3 |

| | | | |
| --- | --- | --- | --- |
| 44500343 | Papillary carcinoma, NOS, of main bronchus | 8050/3-C34.0 | ICDO3 |
| 36532293 | Mixed cell adenocarcinoma of lower lobe, lung | 8323/3-C34.3 | ICDO3 |
| 36531901 | Bronchiolo-alveolar carcinoma, non-mucinous of overlapping lesion of lung | 8252/3-C34.8 | ICDO3 |
| 36538056 | Alveolar adenocarcinoma of lower lobe, lung | 8251/3-C34.3 | ICDO3 |
| 36550624 | Lepidic adenocarcinoma of trachea | 8250/3-C33.9 | ICDO3 |
| 36526155 | Cloacogenic carcinoma of upper lobe, lung | 8124/3-C34.1 | ICDO3 |
| 36558877 | Alveolar adenocarcinoma of lung, NOS | 8251/3-C34.9 | ICDO3 |
| 42512781 | Mixed tumor, malignant, NOS, of upper lobe, lung | 8940/3-C34.1 | ICDO3 |
| 4115276 | Non-small cell lung cancer | 254637007 | SNOMED |
| 4092215 | Malignant neoplasm of carina of bronchus | 187857006 | SNOMED |
| 36535558 | Lepidic adenocarcinoma of overlapping lesion of lung | 8250/3-C34.8 | ICDO3 |
| 45768879 | Primary fetal adenocarcinoma of lung | 707403002 | SNOMED |
| 44498940 | Combined small cell carcinoma of lung, NOS | 8045/3-C34.9 | ICDO3 |
| 44502784 | Adenocarcinoma with squamous metaplasia of upper lobe, lung | 8570/3-C34.1 | ICDO3 |
| 36530830 | Carcinoma, NOS, of overlapping lesion of lung | 8010/3-C34.8 | ICDO3 |
| 44499882 | Adenocarcinoma, NOS, of upper lobe, lung | 8140/3-C34.1 | ICDO3 |
| 44500841 | Large cell carcinoma, NOS, of upper lobe, lung | 8012/3-C34.1 | ICDO3 |
| 44502390 | Solid carcinoma, NOS, of lower lobe, lung | 8230/3-C34.3 | ICDO3 |
| 44501310 | Squamous cell carcinoma, spindle cell of upper lobe, lung | 8074/3-C34.1 | ICDO3 |
| 36519829 | Pleomorphic carcinoma of overlapping lesion of lung | 8022/3-C34.8 | ICDO3 |
| 36561009 | Superficial spreading adenocarcinoma of main bronchus | 8143/3-C34.0 | ICDO3 |
| 36521732 | Small cell carcinoma, NOS, of overlapping lesion of lung | 8041/3-C34.8 | ICDO3 |
| 36555136 | Basaloid carcinoma of middle lobe, lung | 8123/3-C34.2 | ICDO3 |
| 44501086 | Mucoepidermoid carcinoma of lower lobe, lung | 8430/3-C34.3 | ICDO3 |
| 36551189 | Adenocarcinoma with cartilaginous and osseous metaplasia of main bronchus | 8571/3-C34.0 | ICDO3 |
| 36545242 | Adenoid cystic carcinoma of upper lobe, lung | 8200/3-C34.1 | ICDO3 |
| 36549159 | Squamous cell carcinoma, microinvasive of middle lobe, lung | 8076/3-C34.2 | ICDO3 |
| 36518742 | Adenocarcinoma, NOS, of overlapping lesion of lung | 8140/3-C34.8 | ICDO3 |
| 36524452 | Myoepithelial carcinoma of middle lobe, lung | 8982/3-C34.2 | ICDO3 |
| 36549769 | Basal cell adenocarcinoma of upper lobe, lung | 8147/3-C34.1 | ICDO3 |
| 4095450 | Malignant neoplasm of upper lobe bronchus | 187861000 | SNOMED |
| 44502549 | Acinar cell carcinoma of upper lobe, lung | 8550/3-C34.1 | ICDO3 |
| 36547511 | Carcinoma simplex of lower lobe, lung | 8231/3-C34.3 | ICDO3 |
| 42512246 | Minimally invasive adenocarcinoma, mucinous of lower lobe, lung | 8257/3-C34.3 | ICDO3 |
| 36551824 | Non-small cell carcinoma of overlapping lesion of lung | 8046/3-C34.8 | ICDO3 |
| 36563834 | Mixed cell adenocarcinoma of main bronchus | 8323/3-C34.0 | ICDO3 |

| | | | |
|---|---|---|---|
| 45768936 | Primary adenocarcinoma of trachea | 707475005 | SNOMED |
| 44499621 | Spindle cell carcinoma, NOS, of main bronchus | 8032/3-C34.0 | ICDO3 |
| 443399 | Malignant tumor of bronchus | 363493006 | SNOMED |
| 44499488 | Squamous cell carcinoma, NOS, of lower lobe, lung | 8070/3-C34.3 | ICDO3 |
| 36522300 | Papillary carcinoma, NOS, of middle lobe, lung | 8050/3-C34.2 | ICDO3 |
| 44505017 | Adenocarcinoma, metastatic, NOS, of lung, NOS | 8140/6-C34.9 | ICDO3 |
| 44505032 | Acinar cell carcinoma of lung, NOS | 8550/3-C34.9 | ICDO3 |
| 36561870 | Squamous cell carcinoma, adenoid of lung, NOS | 8075/3-C34.9 | ICDO3 |
| 36524040 | Basaloid carcinoma of upper lobe, lung | 8123/3-C34.1 | ICDO3 |
| 45768884 | Primary acinar cell carcinoma of lung | 707409003 | SNOMED |
| 36558787 | Adenocarcinoma of lung, mucinous of trachea | 8253/3-C33.9 | ICDO3 |
| 4110706 | Pancoast tumor | 254638002 | SNOMED |
| 44505023 | Adenocarcinoma of lung, mixed mucinous and non-mucinous of lung, NOS | 8254/3-C34.9 | ICDO3 |
| 45768934 | Primary papillary adenocarcinoma of trachea | 707472008 | SNOMED |
| 36712709 | Primary adenocarcinoma of lower lobe of right lung | 1.07893E+15 | SNOMED |
| 36552385 | Adenocarcinoma of lung, mixed mucinous and non-mucinous of overlapping lesion of lung | 8254/3-C34.8 | ICDO3 |
| 36547828 | Metaplastic carcinoma, NOS, of middle lobe, lung | 8575/3-C34.2 | ICDO3 |
| 36522039 | Squamous cell carcinoma, adenoid of main bronchus | 8075/3-C34.0 | ICDO3 |
| 36518168 | Adenocarcinoid tumor of overlapping lesion of lung | 8245/3-C34.8 | ICDO3 |
| 44505033 | Adenosquamous carcinoma of lung, NOS | 8560/3-C34.9 | ICDO3 |
| 36557699 | Hepatoid adenocarcinoma of upper lobe, lung | 8576/3-C34.1 | ICDO3 |
| 42511962 | Micropapillary carcinoma, NOS, of middle lobe, lung | 8265/3-C34.2 | ICDO3 |
| 42512167 | Fetal adenocarcinoma of overlapping lesion of lung | 8333/3-C34.8 | ICDO3 |
| 36717017 | Primary adenocarcinoma of upper lobe of right lung | 1.07896E+15 | SNOMED |
| 44499626 | Combined small cell carcinoma of upper lobe, lung | 8045/3-C34.1 | ICDO3 |
| 36518808 | Superficial spreading adenocarcinoma of upper lobe, lung | 8143/3-C34.1 | ICDO3 |
| 44500290 | Adenocarcinoma, NOS, of main bronchus | 8140/3-C34.0 | ICDO3 |
| 44502006 | Polygonal cell carcinoma of main bronchus | 8034/3-C34.0 | ICDO3 |
| 44502457 | Squamous cell carcinoma, spindle cell of middle lobe, lung | 8074/3-C34.2 | ICDO3 |
| 762427 | Primary malignant neoplasm of right lung | 3.54741E+14 | SNOMED |
| 36529246 | Carcinoma simplex of main bronchus | 8231/3-C34.0 | ICDO3 |
| 36712981 | Adenocarcinoma of right lung | 1.59564E+16 | SNOMED |
| 605430 | Primary adenocarcinoma of left main bronchus | 1.07889E+15 | SNOMED |
| 36518085 | Granular cell carcinoma of lower lobe, lung | 8320/3-C34.3 | ICDO3 |
| 44500790 | Bronchiolo-alveolar carcinoma, non-mucinous of middle lobe, lung | 8252/3-C34.2 | ICDO3 |

| | | | |
| --- | --- | --- | --- |
| 44502466 | Adenocarcinoma with mixed subtypes of lower lobe, lung | 8255/3-C34.3 | ICDO3 |
| 36538391 | Spindle cell carcinoma, NOS, of overlapping lesion of lung | 8032/3-C34.8 | ICDO3 |
| 45768920 | Primary undifferentiated carcinoma of lung | 707456000 | SNOMED |
| 36531338 | Acinar cell carcinoma of overlapping lesion of lung | 8550/3-C34.8 | ICDO3 |
| 42512311 | Fetal adenocarcinoma of main bronchus | 8333/3-C34.0 | ICDO3 |
| 44505003 | Carcinoma, undifferentiated, NOS, of lung, NOS | 8020/3-C34.9 | ICDO3 |
| 36562727 | Verrucous carcinoma, NOS, of upper lobe, lung | 8051/3-C34.1 | ICDO3 |
| 36559186 | Verrucous carcinoma, NOS, of middle lobe, lung | 8051/3-C34.2 | ICDO3 |
| 45768952 | Primary lymphoepithelial carcinoma of trachea | 707493006 | SNOMED |
| 36565803 | Metaplastic carcinoma, NOS, of lower lobe, lung | 8575/3-C34.3 | ICDO3 |
| 36541732 | Adenocarcinoma with mixed subtypes of trachea | 8255/3-C33.9 | ICDO3 |
| 36558610 | Cloacogenic carcinoma of middle lobe, lung | 8124/3-C34.2 | ICDO3 |
| 36543984 | Squamous cell carcinoma, spindle cell of lung, NOS | 8074/3-C34.9 | ICDO3 |
| 36543960 | Adenocarcinoma with apocrine metaplasia of middle lobe, lung | 8573/3-C34.2 | ICDO3 |
| 36520546 | Lymphoepithelial carcinoma of overlapping lesion of lung | 8082/3-C34.8 | ICDO3 |
| 36566369 | Squamous cell carcinoma, adenoid of overlapping lesion of lung | 8075/3-C34.8 | ICDO3 |
| 42511671 | Epithelial-myoepithelial carcinoma of trachea | 8562/3-C33.9 | ICDO3 |
| 44502764 | Carcinoma, undifferentiated, NOS, of lower lobe, lung | 8020/3-C34.3 | ICDO3 |
| 36549552 | Metaplastic carcinoma, NOS, of main bronchus | 8575/3-C34.0 | ICDO3 |
| 45768881 | Primary adenosquamous carcinoma of lung | 707405009 | SNOMED |
| 44499678 | Small cell carcinoma, NOS, of lower lobe, lung | 8041/3-C34.3 | ICDO3 |
| 44500188 | Non-small cell carcinoma of lower lobe, lung | 8046/3-C34.3 | ICDO3 |
| 44503010 | Basaloid squamous cell carcinoma of lower lobe, lung | 8083/3-C34.3 | ICDO3 |
| 36544737 | Cloacogenic carcinoma of lung, NOS | 8124/3-C34.9 | ICDO3 |
| 44501404 | Adenocarcinoma, NOS, of lower lobe, lung | 8140/3-C34.3 | ICDO3 |
| 44503093 | Mucin-producing adenocarcinoma of lung, NOS | 8481/3-C34.9 | ICDO3 |
| 36536644 | Small cell carcinoma, fusiform cell of main bronchus | 8043/3-C34.0 | ICDO3 |
| 36563105 | Mixed cell adenocarcinoma of middle lobe, lung | 8323/3-C34.2 | ICDO3 |
| 44501585 | Acinar cell carcinoma of middle lobe, lung | 8550/3-C34.2 | ICDO3 |
| 36561274 | Papillary squamous cell carcinoma of middle lobe, lung | 8052/3-C34.2 | ICDO3 |
| 36561699 | Polygonal cell carcinoma of lower lobe, lung | 8034/3-C34.3 | ICDO3 |
| 44499730 | Lymphoepithelial carcinoma of middle lobe, lung | 8082/3-C34.2 | ICDO3 |
| 44502769 | Adenoid cystic carcinoma of lower lobe, lung | 8200/3-C34.3 | ICDO3 |
| 4155293 | Carcinoma of lower lobe, bronchus or lung | 372111007 | SNOMED |
| 36552316 | Small cell carcinoma, fusiform cell of upper lobe, lung | 8043/3-C34.1 | ICDO3 |

| | | | |
|---|---|---|---|
| 36548201 | Squamous cell carcinoma, adenoid of middle lobe, lung | 8075/3-C34.2 | ICDO3 |
| 36545785 | Squamous cell carcinoma, adenoid of lower lobe, lung | 8075/3-C34.3 | ICDO3 |
| 44500713 | Non-small cell carcinoma of main bronchus | 8046/3-C34.0 | ICDO3 |
| 45772942 | Primary verrucous carcinoma of trachea | 707494000 | SNOMED |
| 36544100 | Adenocarcinoid tumor of upper lobe, lung | 8245/3-C34.1 | ICDO3 |
| 36542965 | Carcinoma, anaplastic, NOS, of overlapping lesion of lung | 8021/3-C34.8 | ICDO3 |
| 36556624 | Schneiderian carcinoma of overlapping lesion of lung | 8121/3-C34.8 | ICDO3 |
| 44503004 | Papillary carcinoma, NOS, of lung, NOS | 8050/3-C34.9 | ICDO3 |
| 44500287 | Basaloid squamous cell carcinoma of upper lobe, lung | 8083/3-C34.1 | ICDO3 |
| 36526857 | Medullary carcinoma, NOS, of lung, NOS | 8510/3-C34.9 | ICDO3 |
| 36712707 | Primary adenocarcinoma of lower lobe of left lung | 1.07888E+15 | SNOMED |
| 44504982 | Myoepithelial carcinoma of trachea | 8982/3-C33.9 | ICDO3 |
| 45768921 | Primary spindle cell carcinoma of lung | 707457009 | SNOMED |
| 36526433 | Scirrhous adenocarcinoma of overlapping lesion of lung | 8141/3-C34.8 | ICDO3 |
| 36402516 | Adenocarcinoma,uncertain whether primary or metastatic site of lung, NOS | 8140/9-C34.9 | ICDO3 |
| 36564894 | Myoepithelial carcinoma of overlapping lesion of lung | 8982/3-C34.8 | ICDO3 |
| 36560118 | Papillary squamous cell carcinoma of overlapping lesion of lung | 8052/3-C34.8 | ICDO3 |
| 36550126 | Adenocarcinoma of lung, mixed mucinous and non-mucinous of trachea | 8254/3-C33.9 | ICDO3 |
| 36558515 | Cribriform carcinoma, NOS, of upper lobe, lung | 8201/3-C34.1 | ICDO3 |
| 36523297 | Polygonal cell carcinoma of overlapping lesion of lung | 8034/3-C34.8 | ICDO3 |
| 36559892 | Alveolar adenocarcinoma of overlapping lesion of lung | 8251/3-C34.8 | ICDO3 |
| 44500843 | Pleomorphic carcinoma of main bronchus | 8022/3-C34.0 | ICDO3 |
| 36529915 | Medullary carcinoma, NOS, of overlapping lesion of lung | 8510/3-C34.8 | ICDO3 |
| 36548626 | Adenocarcinoma with mixed subtypes of overlapping lesion of lung | 8255/3-C34.8 | ICDO3 |
| 42512336 | Minimally invasive adenocarcinoma, non-mucinous of lung, NOS | 8256/3-C34.9 | ICDO3 |
| 36560716 | Adenocarcinoma of lung, mixed mucinous and non-mucinous of main bronchus | 8254/3-C34.0 | ICDO3 |
| 36543689 | Small cell carcinoma, fusiform cell of lower lobe, lung | 8043/3-C34.3 | ICDO3 |
| 36549522 | Hepatoid adenocarcinoma of lung, NOS | 8576/3-C34.9 | ICDO3 |
| 44500414 | Adenocarcinoma with mixed subtypes of upper lobe, lung | 8255/3-C34.1 | ICDO3 |
| 36525571 | Squamous cell carcinoma, adenoid of upper lobe, lung | 8075/3-C34.1 | ICDO3 |

| | | | |
|---|---|---|---|
| 44502543 | Mucinous adenocarcinoma of middle lobe, lung | 8480/3-C34.2 | ICDO3 |
| 36526943 | Myoepithelial carcinoma of upper lobe, lung | 8982/3-C34.1 | ICDO3 |
| 45768860 | Primary mucinous cystadenocarcinoma of trachea | 707383000 | SNOMED |
| 36545372 | Carcinoma, anaplastic, NOS, of lung, NOS | 8021/3-C34.9 | ICDO3 |
| 36531543 | Solid carcinoma, NOS, of overlapping lesion of lung | 8230/3-C34.8 | ICDO3 |
| 45768930 | Primary mixed mucinous and non-mucinous bronchiolo-alveolar carcinoma of lung | 707468009 | SNOMED |
| 44500984 | Squamous cell carcinoma, NOS, of upper lobe, lung | 8070/3-C34.1 | ICDO3 |
| 4112738 | Adenocarcinoma of lung | 254626006 | SNOMED |
| 42512569 | Minimally invasive adenocarcinoma, non-mucinous of main bronchus | 8256/3-C34.0 | ICDO3 |
| 36565786 | Cribriform carcinoma, NOS, of overlapping lesion of lung | 8201/3-C34.8 | ICDO3 |
| 36564244 | Adenocarcinoma in villous adenoma of trachea | 8261/3-C33.9 | ICDO3 |
| 44501567 | Basaloid squamous cell carcinoma of middle lobe, lung | 8083/3-C34.2 | ICDO3 |
| 36567740 | Carcinoma, undifferentiated, NOS, of main bronchus | 8020/3-C34.0 | ICDO3 |
| 45768885 | Primary solid carcinoma of lung | 707410008 | SNOMED |
| 36563562 | Granular cell carcinoma of overlapping lesion of lung | 8320/3-C34.8 | ICDO3 |
| 36518654 | Adenocarcinoma with cartilaginous and osseous metaplasia of upper lobe, lung | 8571/3-C34.1 | ICDO3 |
| 36567150 | Squamous cell carcinoma, spindle cell of main bronchus | 8074/3-C34.0 | ICDO3 |
| 45768858 | Primary salivary gland type carcinoma of trachea | 707380002 | SNOMED |
| 36567491 | Clear cell adenocarcinoma, NOS, of overlapping lesion of lung | 8310/3-C34.8 | ICDO3 |
| 36541009 | Epithelioma, malignant of trachea | 8011/3-C33.9 | ICDO3 |
| 36539661 | Polygonal cell carcinoma of lung, NOS | 8034/3-C34.9 | ICDO3 |
| 37109576 | Squamous non-small cell lung cancer | 723301009 | SNOMED |
| 44500415 | Papillary adenocarcinoma, NOS, of lower lobe, lung | 8260/3-C34.3 | ICDO3 |
| 36548825 | Adenocarcinoma with apocrine metaplasia of main bronchus | 8573/3-C34.0 | ICDO3 |
| 36552939 | Squamous cell carcinoma, microinvasive of upper lobe, lung | 8076/3-C34.1 | ICDO3 |
| 44505024 | Adenocarcinoma with mixed subtypes of lung, NOS | 8255/3-C34.9 | ICDO3 |
| 36537768 | Hepatoid adenocarcinoma of lower lobe, lung | 8576/3-C34.3 | ICDO3 |
| 36553787 | Adenocarcinoma of lung, mucinous of middle lobe, lung | 8253/3-C34.2 | ICDO3 |
| 42512102 | Fetal adenocarcinoma of middle lobe, lung | 8333/3-C34.2 | ICDO3 |
| 36548970 | Metaplastic carcinoma, NOS, of overlapping lesion of lung | 8575/3-C34.8 | ICDO3 |

| | | | |
|---|---|---|---|
| 36532437 | Superficial spreading adenocarcinoma of lower lobe, lung | 8143/3-C34.3 | ICDO3 |
| 44501516 | Squamous cell carcinoma, spindle cell of lower lobe, lung | 8074/3-C34.3 | ICDO3 |
| 44500448 | Adenocarcinoma of lung, mucinous of upper lobe, lung | 8253/3-C34.1 | ICDO3 |
| 42512456 | Micropapillary carcinoma, NOS, of main bronchus | 8265/3-C34.0 | ICDO3 |
| 45768856 | Primary myoepithelial carcinoma of trachea | 707378008 | SNOMED |
| 42511851 | Cystadenocarcinoma, NOS, of lower lobe, lung | 8440/3-C34.3 | ICDO3 |
| 36529321 | Polygonal cell carcinoma of upper lobe, lung | 8034/3-C34.1 | ICDO3 |
| 36551818 | Adenocarcinoma with apocrine metaplasia of overlapping lesion of lung | 8573/3-C34.8 | ICDO3 |
| 36567589 | Cloacogenic carcinoma of lower lobe, lung | 8124/3-C34.3 | ICDO3 |
| 36531398 | Lymphoepithelial carcinoma of lower lobe, lung | 8082/3-C34.3 | ICDO3 |
| 45768862 | Primary undifferentiated carcinoma of trachea | 707385007 | SNOMED |
| 36526019 | Adenocarcinoma with cartilaginous and osseous metaplasia of middle lobe, lung | 8571/3-C34.2 | ICDO3 |
| 45768886 | Primary papillary adenocarcinoma of lung | 707411007 | SNOMED |
| 4111805 | Squamous cell carcinoma of bronchus | 254622008 | SNOMED |
| 36536294 | Small cell carcinoma, fusiform cell of middle lobe, lung | 8043/3-C34.2 | ICDO3 |
| 44501357 | Acinar cell carcinoma of lower lobe, lung | 8550/3-C34.3 | ICDO3 |
| 36558592 | Basaloid carcinoma of main bronchus | 8123/3-C34.0 | ICDO3 |
| 36538987 | Verrucous carcinoma, NOS, of lower lobe, lung | 8051/3-C34.3 | ICDO3 |
| 36555703 | Papillary adenocarcinoma, NOS, of overlapping lesion of lung | 8260/3-C34.8 | ICDO3 |
| 36556267 | Schneiderian carcinoma of upper lobe, lung | 8121/3-C34.1 | ICDO3 |
| 42512222 | Minimally invasive adenocarcinoma, mucinous of main bronchus | 8257/3-C34.0 | ICDO3 |
| 36534394 | Papillary carcinoma, NOS, of trachea | 8050/3-C33.9 | ICDO3 |
| 36519384 | Cribriform carcinoma, NOS, of lung, NOS | 8201/3-C34.9 | ICDO3 |
| 36535081 | Adenosquamous carcinoma of overlapping lesion of lung | 8560/3-C34.8 | ICDO3 |
| 44499915 | Clear cell adenocarcinoma, NOS, of upper lobe, lung | 8310/3-C34.1 | ICDO3 |
| 36539579 | Adenocarcinoma in tubulovillous adenoma of trachea | 8263/3-C33.9 | ICDO3 |
| 602150 | Primary adenocarcinoma of middle lobe of right lung | 1.07895E+15 | SNOMED |
| 44502949 | Clear cell adenocarcinoma, NOS, of lower lobe, lung | 8310/3-C34.3 | ICDO3 |
| 44505027 | Fetal adenocarcinoma of lung, NOS | 8333/3-C34.9 | ICDO3 |
| 44502623 | Adenocarcinoma of lung, mucinous of lower lobe, lung | 8253/3-C34.3 | ICDO3 |
| 44502885 | Adenosquamous carcinoma of middle lobe, lung | 8560/3-C34.2 | ICDO3 |
| 44505011 | Squamous cell carcinoma, NOS, of lung, NOS | 8070/3-C34.9 | ICDO3 |
| 44501124 | Large cell carcinoma, NOS, of lower lobe, lung | 8012/3-C34.3 | ICDO3 |

| | | | |
| --- | --- | --- | --- |
| 45768857 | Primary mucoepidermoid carcinoma of trachea | 707379000 | SNOMED |
| 44505025 | Papillary adenocarcinoma, NOS, of lung, NOS | 8260/3-C34.9 | ICDO3 |
| 44499686 | Adenoid cystic carcinoma of middle lobe, lung | 8200/3-C34.2 | ICDO3 |
| 762426 | Primary malignant neoplasm of left lung | 3.54701E+14 | SNOMED |
| 42512620 | Minimally invasive adenocarcinoma, mucinous of lung, NOS | 8257/3-C34.9 | ICDO3 |
| 44502703 | Adenocarcinoma with mixed subtypes of middle lobe, lung | 8255/3-C34.2 | ICDO3 |
| 44499688 | Bronchiolo-alveolar carcinoma, non-mucinous of upper lobe, lung | 8252/3-C34.1 | ICDO3 |
| 36525066 | Epithelioma, malignant of upper lobe, lung | 8011/3-C34.1 | ICDO3 |
| 36567546 | Mixed cell adenocarcinoma of upper lobe, lung | 8323/3-C34.1 | ICDO3 |
| 36543187 | Carcinoma, anaplastic, NOS, of upper lobe, lung | 8021/3-C34.1 | ICDO3 |
| 36535903 | Squamous cell carcinoma, spindle cell of overlapping lesion of lung | 8074/3-C34.8 | ICDO3 |
| 602149 | Primary adenocarcinoma of right main bronchus | 1.07894E+15 | SNOMED |
| 44501558 | Pleomorphic carcinoma of middle lobe, lung | 8022/3-C34.2 | ICDO3 |
| 44499741 | Lepidic adenocarcinoma of lung, NOS | 8250/3-C34.9 | ICDO3 |
| 36563276 | Glassy cell carcinoma of overlapping lesion of lung | 8015/3-C34.8 | ICDO3 |
| 44501411 | Mucin-producing adenocarcinoma of lower lobe, lung | 8481/3-C34.3 | ICDO3 |
| 36530839 | Adenocarcinoma with squamous metaplasia of lower lobe, lung | 8570/3-C34.3 | ICDO3 |
| 45772938 | Primary papillary squamous cell carcinoma of lung | 707455001 | SNOMED |
| 44501471 | Non-small cell carcinoma of middle lobe, lung | 8046/3-C34.2 | ICDO3 |
| 36564670 | Medullary carcinoma, NOS, of upper lobe, lung | 8510/3-C34.1 | ICDO3 |
| 45768935 | Primary mucinous adenocarcinoma of trachea | 707473003 | SNOMED |
| 45768931 | Primary non-mucinous bronchiolo-alveolar carcinoma of lung | 707469001 | SNOMED |
| 4092218 | Malignant neoplasm of middle lobe bronchus | 187865009 | SNOMED |
| 36565647 | Large cell carcinoma, NOS, of overlapping lesion of lung | 8012/3-C34.8 | ICDO3 |
| 42539251 | Adenocarcinoma of left lung | 1.59563E+16 | SNOMED |
| 44500072 | Mucinous adenocarcinoma of upper lobe, lung | 8480/3-C34.1 | ICDO3 |
| 36537250 | Superficial spreading adenocarcinoma of lung, NOS | 8143/3-C34.9 | ICDO3 |
| 36556614 | Clear cell adenocarcinoma, NOS, of middle lobe, lung | 8310/3-C34.2 | ICDO3 |
| 36555685 | Medullary carcinoma, NOS, of middle lobe, lung | 8510/3-C34.2 | ICDO3 |
| 44500542 | Small cell carcinoma, NOS, of lung, NOS | 8041/3-C34.9 | ICDO3 |
| 36520748 | Adenocarcinoma of lung, mixed mucinous and non-mucinous of middle lobe, lung | 8254/3-C34.2 | ICDO3 |
| 36548193 | Adenocarcinoma with cartilaginous and osseous metaplasia of lung, NOS | 8571/3-C34.9 | ICDO3 |
| 45768918 | Primary clear cell squamous cell carcinoma of lung | 707453008 | SNOMED |

| | | | |
|---|---|---|---|
| 36541640 | Squamous cell carcinoma, microinvasive of overlapping lesion of lung | 8076/3-C34.8 | ICDO3 |
| 36545761 | Hepatoid adenocarcinoma of main bronchus | 8576/3-C34.0 | ICDO3 |
| 36522427 | Metaplastic carcinoma, NOS, of upper lobe, lung | 8575/3-C34.1 | ICDO3 |
| 36566002 | Epithelioma, malignant of main bronchus | 8011/3-C34.0 | ICDO3 |
| 44500183 | Large cell carcinoma, NOS, of middle lobe, lung | 8012/3-C34.2 | ICDO3 |
| 36543615 | Adenocarcinoma with apocrine metaplasia of lower lobe, lung | 8573/3-C34.3 | ICDO3 |
| 45768932 | Primary mucinous bronchiolo-alveolar carcinoma of lung | 707470000 | SNOMED |
| 36538582 | Verrucous carcinoma, NOS, of lung, NOS | 8051/3-C34.9 | ICDO3 |
| 44501335 | Squamous cell carcinoma, NOS, of main bronchus | 8070/3-C34.0 | ICDO3 |
| 36541713 | Basaloid squamous cell carcinoma of overlapping lesion of lung | 8083/3-C34.8 | ICDO3 |
| 4157333 | Malignant neoplasm of main bronchus | 372065009 | SNOMED |
| 44503538 | Carcinoma, undifferentiated, NOS, of upper lobe, lung | 8020/3-C34.1 | ICDO3 |
| 4094876 | Malignant neoplasm of lower lobe, bronchus or lung | 187868006 | SNOMED |
| 44505016 | Adenocarcinoma, NOS, of lung, NOS | 8140/3-C34.9 | ICDO3 |
| 36560845 | Acinar cell carcinoma of main bronchus | 8550/3-C34.0 | ICDO3 |
| 36562863 | Hepatoid adenocarcinoma of middle lobe, lung | 8576/3-C34.2 | ICDO3 |
| 44501136 | Cribriform carcinoma, NOS, of trachea | 8201/3-C33.9 | ICDO3 |
| 44499676 | Carcinoma, anaplastic, NOS, of lower lobe, lung | 8021/3-C34.3 | ICDO3 |
| 36536437 | Adenoid cystic carcinoma of main bronchus | 8200/3-C34.0 | ICDO3 |
| 42512859 | Minimally invasive adenocarcinoma, non-mucinous of lower lobe, lung | 8256/3-C34.3 | ICDO3 |
| 44500971 | Large cell carcinoma, NOS, of lung, NOS | 8012/3-C34.9 | ICDO3 |
| 36525316 | Alveolar adenocarcinoma of main bronchus | 8251/3-C34.0 | ICDO3 |
| 36539915 | Adenocarcinoma with apocrine metaplasia of lung, NOS | 8573/3-C34.9 | ICDO3 |
| 36550178 | Superficial spreading adenocarcinoma of trachea | 8143/3-C33.9 | ICDO3 |
| 36535997 | Pleomorphic carcinoma of trachea | 8022/3-C33.9 | ICDO3 |
| 36567179 | Granular cell carcinoma of main bronchus | 8320/3-C34.0 | ICDO3 |
| 36526753 | Metaplastic carcinoma, NOS, of lung, NOS | 8575/3-C34.9 | ICDO3 |
| 44504988 | Carcinoma, NOS, of main bronchus | 8010/3-C34.0 | ICDO3 |
| 36545406 | Glassy cell carcinoma of middle lobe, lung | 8015/3-C34.2 | ICDO3 |
| 42512616 | Minimally invasive adenocarcinoma, mucinous of overlapping lesion of lung | 8257/3-C34.8 | ICDO3 |
| 36523412 | Schneiderian carcinoma of lower lobe, lung | 8121/3-C34.3 | ICDO3 |
| 44505004 | Pleomorphic carcinoma of lung, NOS | 8022/3-C34.9 | ICDO3 |
| 4110589 | Large cell carcinoma of lung | 254629004 | SNOMED |
| 36551562 | Adenocarcinoid tumor of main bronchus | 8245/3-C34.0 | ICDO3 |
| 36517557 | Epithelioma, malignant of middle lobe, lung | 8011/3-C34.2 | ICDO3 |
| 45768880 | Primary mixed subtype adenocarcinoma of lung | 707404008 | SNOMED |
| 44501559 | Spindle cell carcinoma, NOS, of upper lobe, lung | 8032/3-C34.1 | ICDO3 |

| | | | |
|---|---|---|---|
| 36534747 | Cribriform carcinoma, NOS, of middle lobe, lung | 8201/3-C34.2 | ICDO3 |
| 44505008 | Non-small cell carcinoma of lung, NOS | 8046/3-C34.9 | ICDO3 |
| 36521066 | Scirrhous adenocarcinoma of main bronchus | 8141/3-C34.0 | ICDO3 |
| 36538830 | Cloacogenic carcinoma of overlapping lesion of lung | 8124/3-C34.8 | ICDO3 |
| 36536720 | Basaloid carcinoma of overlapping lesion of lung | 8123/3-C34.8 | ICDO3 |
| 44505018 | Adenoid cystic carcinoma of lung, NOS | 8200/3-C34.9 | ICDO3 |
| 44500114 | Carcinoma, undifferentiated, NOS, of middle lobe, lung | 8020/3-C34.2 | ICDO3 |
| 36553379 | Epithelial-myoepithelial carcinoma of upper lobe, lung | 8562/3-C34.1 | ICDO3 |
| 36541038 | Scirrhous adenocarcinoma of lower lobe, lung | 8141/3-C34.3 | ICDO3 |
| 36558543 | Carcinoma, undifferentiated, NOS, of overlapping lesion of lung | 8020/3-C34.8 | ICDO3 |
| 36540041 | Medullary carcinoma, NOS, of main bronchus | 8510/3-C34.0 | ICDO3 |
| 44505019 | Solid carcinoma, NOS, of lung, NOS | 8230/3-C34.9 | ICDO3 |
| 36545286 | Solid carcinoma, NOS, of middle lobe, lung | 8230/3-C34.2 | ICDO3 |
| 44500000 | Small cell carcinoma, NOS, of middle lobe, lung | 8041/3-C34.2 | ICDO3 |
| 36537230 | Verrucous carcinoma, NOS, of main bronchus | 8051/3-C34.0 | ICDO3 |
| 36539178 | Myoepithelial carcinoma of lower lobe, lung | 8982/3-C34.3 | ICDO3 |
| 44505005 | Spindle cell carcinoma, NOS, of lung, NOS | 8032/3-C34.9 | ICDO3 |
| 36539453 | Villous adenocarcinoma of trachea | 8262/3-C33.9 | ICDO3 |
| 44502109 | Mucoepidermoid carcinoma of middle lobe, lung | 8430/3-C34.2 | ICDO3 |
| 45768917 | Primary mucinous adenocarcinoma of lung | 707452003 | SNOMED |
| 36538057 | Schneiderian carcinoma of lung, NOS | 8121/3-C34.9 | ICDO3 |
| 44503098 | Adenosquamous carcinoma of lower lobe, lung | 8560/3-C34.3 | ICDO3 |
| 36548902 | Basaloid carcinoma of lower lobe, lung | 8123/3-C34.3 | ICDO3 |
| 42512801 | Micropapillary carcinoma, NOS, of overlapping lesion of lung | 8265/3-C34.8 | ICDO3 |
| 44500577 | Papillary carcinoma, NOS, of upper lobe, lung | 8050/3-C34.1 | ICDO3 |
| 36541263 | Glassy cell carcinoma of upper lobe, lung | 8015/3-C34.1 | ICDO3 |
| 36536903 | Adenocarcinoma with squamous metaplasia of overlapping lesion of lung | 8570/3-C34.8 | ICDO3 |
| 44500302 | Mucin-producing adenocarcinoma of main bronchus | 8481/3-C34.0 | ICDO3 |
| 44502329 | Adenocarcinoma, NOS, of middle lobe, lung | 8140/3-C34.2 | ICDO3 |
| 36530069 | Mucin-producing adenocarcinoma of overlapping lesion of lung | 8481/3-C34.8 | ICDO3 |
| 36524072 | Combined small cell carcinoma of middle lobe, lung | 8045/3-C34.2 | ICDO3 |
| 44505028 | Mucoepidermoid carcinoma of lung, NOS | 8430/3-C34.9 | ICDO3 |
| 44502341 | Mucinous adenocarcinoma of lower lobe, lung | 8480/3-C34.3 | ICDO3 |
| 36566849 | Basal cell adenocarcinoma of lower lobe, lung | 8147/3-C34.3 | ICDO3 |
| 36521546 | Superficial spreading adenocarcinoma of overlapping lesion of lung | 8143/3-C34.8 | ICDO3 |
| 44501613 | Papillary squamous cell carcinoma of upper lobe, lung | 8052/3-C34.1 | ICDO3 |

| | | | |
|---|---|---|---|
| 36617821 | Lung adenocarcinoma | 10025031 | MedDRA |
| 36617894 | Lung neoplasm malignant | 10058467 | MedDRA |
| 4311499 | Primary malignant neoplasm of respiratory tract | 93986008 | SNOMED |
| 43054102 | Small cell lung cancer | 10041067 | MedDRA |
| 36617835 | Lung squamous cell carcinoma stage unspecified | 10025126 | MedDRA |
| 36617836 | Non-small cell lung cancer | 10061873 | MedDRA |
| 43054090 | Squamous cell carcinoma of lung | 10041826 | MedDRA |
| 257513 | Carcinoid tumor of lung | 254627002 | SNOMED |
| 36603406 | Non-small cell neoplasms malignant of the respiratory tract cell type specified | 10029664 | MedDRA |
| 36617886 | Lung cancer metastatic | 10050017 | MedDRA |
| 4112739 | Oat cell carcinoma of lung | 254633006 | SNOMED |
| 44499726 | Squamous cell carcinoma, large cell, nonkeratinizing, NOS, of lung, NOS | 8072/3-C34.9 | ICDO3 |
| 44499794 | Squamous cell carcinoma, large cell, nonkeratinizing, NOS, of upper lobe, lung | 8072/3-C34.1 | ICDO3 |
| 44500190 | Squamous cell carcinoma, keratinizing, NOS, of lower lobe, lung | 8071/3-C34.3 | ICDO3 |
| 44500433 | Squamous cell carcinoma, large cell, nonkeratinizing, NOS, of main bronchus | 8072/3-C34.0 | ICDO3 |
| 44501188 | Squamous cell carcinoma, keratinizing, NOS, of main bronchus | 8071/3-C34.0 | ICDO3 |
| 44501707 | Squamous cell carcinoma, keratinizing, NOS, of lung, NOS | 8071/3-C34.9 | ICDO3 |
| 44502921 | Squamous cell carcinoma, keratinizing, NOS, of middle lobe, lung | 8071/3-C34.2 | ICDO3 |
| 44503136 | Squamous cell carcinoma, keratinizing, NOS, of upper lobe, lung | 8071/3-C34.1 | ICDO3 |
| 44503138 | Squamous cell carcinoma, large cell, nonkeratinizing, NOS, of lower lobe, lung | 8072/3-C34.3 | ICDO3 |
| 36520827 | Squamous cell carcinoma, large cell, nonkeratinizing, NOS, of overlapping lesion of lung | 8072/3-C34.8 | ICDO3 |
| 36547553 | Tumor cells, malignant of upper lobe, lung | 8001/3-C34.1 | ICDO3 |
| 36564290 | Tumor cells, malignant of lower lobe, lung | 8001/3-C34.3 | ICDO3 |
| 36568135 | Tumor cells, malignant of main bronchus | 8001/3-C34.0 | ICDO3 |
| 36568204 | Tumor cells, malignant of lung, NOS | 8001/3-C34.9 | ICDO3 |

**Table S3: Standardised mean difference of prodromes 365 to 31 days before cancer diagnosis among lung cancer patients compared to age and sex matched controls.**

| Database | Concept name (concept ID) | Lung Cancer Patients (%) | Matched patients (%) | Standardised mean difference (SMD) | Prodromes group |
|---|---|---|---|---|---|
| THIN Belgium | Acute bronchitis (260139) | 13.6 | 2.76 | 0.405 | Low respiratory infection |

| | | | | | |
|---|---|---|---|---|---|
| CPRD GOLD | Cough (254761) | 21.2 | 7.38 | 0.402 | Cough |
| EstBB | Pneumonia (255848) | 8.18 | 1.36 | 0.324 | Low respiratory infection |
| THIN UK | Dyspnea (312437) | 9.86 | 2.27 | 0.322 | Dyspnea |
| CPRD GOLD | Dyspnea (312437) | 10.4 | 2.66 | 0.318 | Dyspnea |
| THIN UK | Cough (254761) | 13 | 4.51 | 0.304 | Cough |
| THIN Belgium | Disorders of initiating and maintaining sleep (439708) | 18.9 | 9.02 | 0.288 | Sleep disorders |
| THIN Spain | Acute bronchitis (260139) | 13.8 | 5.5 | 0.284 | Low respiratory infection |
| DA Germany | Acute bronchitis (260139) | 6.37 | 1.08 | 0.282 | Low respiratory infection |
| THIN Belgium | Constipation (75860) | 6.4 | 1.17 | 0.277 | GI symptoms |
| CPRD GOLD | Hemoptysis (261687) | 3.9 | 0.16 | 0.268 | Hemoptysis |
| THIN Spain | Chest pain (77670) | 7.75 | 2.11 | 0.263 | Chest pain |
| THIN UK | C/O - cough (4158493) | 10.1 | 3.51 | 0.262 | Cough |
| THIN UK | Lower respiratory tract infection (4175297) | 8.48 | 2.58 | 0.26 | Low respiratory infection |
| THIN UK | Medical Research Council Dyspnoea scale grade 3 (4307188) | 5.84 | 1.16 | 0.257 | Dyspnea |
| EstBB | Acute bronchitis (260139) | 11.7 | 4.7 | 0.256 | Low respiratory infection |
| THIN Spain | Infective pneumonia (443410) | 5.04 | 0.77 | 0.256 | Low respiratory infection |
| THIN Spain | Acute exacerbation of chronic obstructive bronchitis (46270376) | 7.28 | 1.95 | 0.256 | COPD Exacerbation |
| THIN Belgium | Nausea and vomiting (27674) | 6.19 | 1.38 | 0.254 | GI symptoms |
| CPRD GOLD | Lower respiratory tract infection (4175297) | 8.76 | 2.9 | 0.252 | Low respiratory infection |
| THIN Belgium | Low back pain (194133) | 12.2 | 5.2 | 0.249 | Back pain |
| THIN UK | Hemoptysis (261687) | 3.39 | 0.15 | 0.248 | Hemoptysis |
| THIN Belgium | Acute upper respiratory infection (257011) | 8.29 | 2.76 | 0.244 | Upper respiratory infection |
| THIN Belgium | Pain (4329041) | 7.76 | 2.44 | 0.244 | Pain (generally) |
| THIN Spain | Bronchitis (256451) | 11 | 4.53 | 0.244 | Low respiratory infection |
| THIN Spain | Abnormal breathing (4305080) | 7.08 | 2.11 | 0.239 | Dyspnea |
| SIDIAP | Solitary nodule of lung (4142875) | 2.97 | 0.09 | 0.236 | Lung nodule |
| THIN Spain | Chronic bronchitis (255841) | 4.74 | 0.87 | 0.236 | Low respiratory infection |

| | | | | | |
|---|---|---|---|---|---|
| THIN Belgium | Spondylosis (4227449) | 6.82 | 2.02 | 0.235 | Back pain |
| THIN UK | Medical Research Council Dyspnoea scale grade 2 (4193263) | 6.3 | 1.72 | 0.235 | Dyspnea |
| CPRD GOLD | Chronic obstructive lung disease (255573) | 4.35 | 0.74 | 0.231 | Dyspnea |
| CPRD GOLD | Chest pain (77670) | 6.66 | 2.01 | 0.23 | Chest pain |
| THIN Belgium | Cough (254761) | 11.54 | 5.31 | 0.226 | Cough |
| THIN UK | Acute exacerbation of chronic obstructive airways disease (257004) | 4.07 | 0.68 | 0.224 | COPD Exacerbation |
| DA Germany | Bronchitis (256451) | 3.79 | 0.57 | 0.222 | Low respiratory infection |
| DA Germany | Cough (254761) | 3.66 | 0.57 | 0.216 | Cough |
| EstBB | Iron deficiency anemia (436659) | 4.55 | 1.06 | 0.213 | Anemia |
| CPRD GOLD | Acute lower respiratory tract infection (4307774) | 5.39 | 1.53 | 0.212 | Low respiratory infection |
| THIN Romania | Acute exacerbation of chronic obstructive airways disease (257004) | 4.52 | 1.05 | 0.212 | COPD Exacerbation |
| THIN Spain | Cough (254761) | 6.01 | 1.91 | 0.211 | Cough |
| THIN UK | Medical Research Council Dyspnoea scale grade 4 (4310172) | 4.01 | 0.8 | 0.211 | Dyspnea |
| CPRD GOLD | Acute exacerbation of chronic obstructive airways disease (257004) | 3.44 | 0.54 | 0.209 | COPD Exacerbation |
| THIN Belgium | Common cold (260427) | 7.03 | 2.65 | 0.205 | Upper respiratory infection |
| THIN Romania | Pneumonia (255848) | 4.1 | 0.91 | 0.205 | Low respiratory infection |
| THIN UK | Chest pain (77670) | 5.95 | 1.97 | 0.205 | Chest pain |
| EstBB | Mixed asthma (4110051) | 8.18 | 3.48 | 0.202 | Asthma symptoms |
| DA Germany | Pneumonia (255848) | 2.63 | 0.24 | 0.202 | Low respiratory infection |
| CPRD GOLD | Medical Research Council Dyspnoea scale grade 3 (4307188) | 3.99 | 0.91 | 0.2 | Dyspnea |
| DA Germany | Dyspnea (312437) | 3.05 | 0.44 | 0.2 | Dyspnea |
| THIN Belgium | Gastritis (201340) | 7.76 | 3.29 | 0.197 | GI symptoms |
| THIN Romania | Acute bronchitis (260139) | 9.67 | 4.62 | 0.197 | Low respiratory infection |
| SIDIAP | Pneumonia (255848) | 3.61 | 0.76 | 0.196 | Low respiratory infection |
| DA Germany | Acute upper respiratory infection (257011) | 4.86 | 1.51 | 0.192 | Upper respiratory infection |
| DA Germany | Gastritis (201340) | 3.77 | 0.9 | 0.191 | GI symptoms |

| | | | | | |
|---|---|---|---|---|---|
| DA Germany | Nerve root disorder (4216397) | 7.54 | 3.29 | 0.189 | Pain (generally) |
| THIN UK | Acute lower respiratory tract infection (4307774) | 4.7 | 1.47 | 0.188 | Low respiratory infection |
| DA Germany | Acute exacerbation of chronic obstructive airways disease (257004) | 2.17 | 0.17 | 0.187 | COPD Exacerbation |
| THIN Romania | Bronchitis (256451) | 5.77 | 2.14 | 0.187 | Low respiratory infection |
| CPRD GOLD | Medical Research Council Dyspnoea scale grade 2 (4193263) | 4.41 | 1.33 | 0.185 | Dyspnea |
| DA Germany | Asthma (317009) | 3.16 | 0.64 | 0.185 | Asthma symptoms |
| SIDIAP | Hemoptysis (261687) | 1.9 | 0.12 | 0.179 | Hemoptysis |
| CPRD GOLD | Medical Research Council Dyspnoea scale grade 4 (4310172) | 2.76 | 0.52 | 0.177 | Dyspnea |
| DA Germany | Gastro-esophageal reflux disease with esophagitis (30437) | 3.78 | 1.09 | 0.175 | GI symptoms |
| THIN Romania | Chronic obstructive pulmonary disease with acute lower respiratory infection (4110056) | 3.03 | 0.7 | 0.173 | COPD Exacerbation |
| THIN Belgium | Intrinsic asthma (4145497) | 4.2 | 1.38 | 0.172 | Asthma symptoms |
| THIN Belgium | Depressive disorder (440383) | 11.02 | 6.26 | 0.17 | Anxiety/Depression |
| EstBB | Chronic respiratory failure (314971) | 3.03 | 0.76 | 0.167 | Respiratory failure |
| SIDIAP | Cough (254761) | 4.52 | 1.65 | 0.167 | Cough |
| THIN Italy | Acute bronchitis (260139) | 3.06 | 0.81 | 0.164 | Low respiratory infection |
| CPRD GOLD | Finding of pulse rate (4103199) | 16.87 | 11.24 | 0.163 | Arrhythmia |
| SIDIAP | Acute exacerbation of chronic obstructive airways disease (257004) | 2.33 | 0.44 | 0.162 | COPD Exacerbation |
| DA Germany | Heart failure (316139) | 3.07 | 0.84 | 0.162 | Heart failure |
| THIN Belgium | Disorder of intestine (201618) | 4.3 | 1.59 | 0.161 | GI symptoms |
| EstBB | Atrial arrhythmia (4068155) | 13.48 | 8.48 | 0.16 | Arrhythmia |
| THIN UK | Productive cough (4102774) | 3.25 | 0.97 | 0.159 | Cough |
| THIN Italy | Inflammatory disorder of digestive tract (4043371) | 3.71 | 1.27 | 0.157 | GI symptoms |
| DA Germany | Depressive disorder (440383) | 3.61 | 1.22 | 0.156 | Anxiety/Depression |
| THIN Romania | Bacterial pneumonia (257315) | 3.03 | 0.88 | 0.156 | Low respiratory infection |
| SIDIAP | Acute lower respiratory tract infection (4307774) | 5.23 | 2.29 | 0.155 | Low respiratory infection |
| SIDIAP | Respiratory failure (4256228) | 2.87 | 0.83 | 0.152 | Respiratory failure |

| | | | | | |
|---|---|---|---|---|---|
| THIN Spain | Tracheobronchial disorder (252662) | 3.71 | 1.34 | 0.152 | Low respiratory infection |
| CPRD GOLD | Productive cough (4102774) | 3.18 | 1.02 | 0.151 | Cough |
| THIN Belgium | Polyarthropathy (75897) | 4.09 | 1.59 | 0.151 | Arthritis |
| SIDIAP | Pleural effusion (254061) | 1.67 | 0.23 | 0.149 | Pleural effusion |
| DA Germany | Low back pain (194133) | 3.56 | 1.31 | 0.146 | Back pain |
| DA Germany | Sleep disorder (435524) | 2.39 | 0.63 | 0.145 | Sleep disorders |
| THIN Belgium | Osteoporosis (80502) | 4.41 | 1.91 | 0.143 | Osteoporosis |
| CPRD GOLD | Pleural effusion (254061) | 1.24 | 0.09 | 0.142 | Pleural effusion |
| DA Germany | Metastatic malignant neoplasm (432851) | 1.46 | 0.18 | 0.142 | Metastasis |
| DA Germany | Chronic pain (436096) | 2.94 | 1 | 0.14 | Pain (generally) |
| THIN Romania | Viral pneumonia (261326) | 3.58 | 1.4 | 0.14 | Low respiratory infection |
| THIN UK | Backache (134736) | 4.65 | 2.14 | 0.139 | Back pain |
| DA Germany | Anemia (439777) | 1.95 | 0.45 | 0.138 | Anemia |
| THIN Belgium | Esophagitis (30753) | 8.18 | 4.78 | 0.138 | GI symptoms |
| DA Germany | Iron deficiency anemia (436659) | 1.78 | 0.37 | 0.137 | Anemia |
| CPRD GOLD | Backache (134736) | 4.52 | 2.09 | 0.136 | Back pain |
| THIN Spain | Bronchopneumonia (256722) | 1.7 | 0.34 | 0.136 | Low respiratory infection |
| SIDIAP | Dyspnea (312437) | 2.34 | 0.69 | 0.135 | Dyspnea |
| DA Germany | Inflammatory disorder of digestive tract (4043371) | 2.49 | 0.78 | 0.135 | GI symptoms |
| THIN Belgium | Diarrhea (196523) | 2.94 | 1.06 | 0.135 | GI symptoms |
| SIDIAP | Chest pain (77670) | 3.1 | 1.17 | 0.134 | Chest pain |
| SIDIAP | Acute bronchitis (260139) | 4.3 | 1.97 | 0.134 | Low respiratory infection |
| THIN Belgium | Sleep disorder (435524) | 3.25 | 1.27 | 0.134 | Sleep disorders |
| THIN UK | Pleural effusion (254061) | 1.14 | 0.1 | 0.133 | Pleural effusion |
| THIN Italy | Gastro-esophageal reflux disease with esophagitis (30437) | 2.31 | 0.71 | 0.131 | GI symptoms |
| DA Germany | Constipation (75860) | 1.82 | 0.45 | 0.13 | GI symptoms |
| DA Germany | Urinary tract infectious disease (81902) | 3.24 | 1.32 | 0.129 | UTI |
| EstBB | Muscle pain (442752) | 2.58 | 0.91 | 0.128 | Pain (generally) |
| EstBB | Acute laryngitis and/or tracheitis (4173027) | 2.58 | 0.91 | 0.128 | Upper respiratory infection |
| DA Germany | Chest pain (77670) | 1.51 | 0.3 | 0.128 | Chest pain |
| THIN Spain | Anxiety state (4113821) | 14.06 | 9.9 | 0.128 | Anxiety/Depression |
| THIN Spain | Abnormal body temperature (4047791) | 2 | 0.57 | 0.127 | Fever |

| | | | | | |
|---|---|---|---|---|---|
| EstBB | Gastro-esophageal reflux disease with esophagitis (30437) | 3.48 | 1.52 | 0.126 | GI symptoms |
| DA Germany | Nausea and vomiting (27674) | 1.38 | 0.25 | 0.126 | GI symptoms |
| SIDIAP | Chronic obstructive pulmonary disease with acute lower respiratory infection (4110056) | 1.6 | 0.37 | 0.125 | COPD Exacerbation |
| DA Germany | Atrial arrhythmia (4068155) | 2.45 | 0.86 | 0.125 | Arrhythmia |
| THIN Romania | Iron deficiency anemia (436659) | 4.59 | 2.31 | 0.125 | Anemia |
| EstBB | Chest pain (77670) | 2.73 | 1.06 | 0.123 | Chest pain |
| SIDIAP | Secondary malignant neoplasm of lung (254591) | 0.94 | 0.07 | 0.123 | Metastasis |
| THIN Belgium | Anxiety disorder (442077) | 6.4 | 3.72 | 0.123 | Anxiety/Depression |
| THIN Spain | Insomnia (436962) | 11.29 | 7.68 | 0.123 | Sleep disorders |
| THIN Spain | Malaise and fatigue (439926) | 3.11 | 1.31 | 0.123 | Malaise |
| EstBB | Gastroesophageal reflux disease (318800) | 9.85 | 6.52 | 0.122 | GI symptoms |
| DA Germany | Simple goiter (141825) | 2.31 | 0.81 | 0.121 | Adenopathy |
| THIN Spain | Pain in thoracic spine (312998) | 4.54 | 2.35 | 0.12 | Back pain |
| THIN UK | Medical Research Council Dyspnoea scale grade 5 (4192279) | 1 | 0.12 | 0.118 | Dyspnea |
| SIDIAP | Lymphadenopathy (315085) | 1.03 | 0.14 | 0.117 | Adenopathy |
| DA Germany | Pain (4329041) | 1.55 | 0.4 | 0.117 | Pain (generally) |
| CPRD GOLD | Hoarse (4177176) | 1.23 | 0.24 | 0.116 | Hoarse voice |
| SIDIAP | Swelling / lump finding (443257) | 1.46 | 0.36 | 0.116 | Adenopathy |
| THIN Spain | Generalized aches and pains (438867) | 2.54 | 1.01 | 0.116 | Pain (generally) |
| THIN Italy | Cough (254761) | 1.81 | 0.56 | 0.116 | Cough |
| THIN Italy | Atrial fibrillation (313217) | 3.66 | 1.77 | 0.116 | Arrhythmia |
| DA Germany | Abdominal pain (200219) | 1.86 | 0.6 | 0.115 | GI symptoms |
| EstBB | Chronic superficial gastritis (4057513) | 2.12 | 0.76 | 0.114 | GI symptoms |
| DA Germany | Bronchopneumonia (256722) | 0.88 | 0.09 | 0.114 | Low respiratory infection |
| THIN Belgium | Joint pain (77074) | 3.36 | 1.59 | 0.114 | Arthritis |
| THIN Belgium | Heart failure (316139) | 3.36 | 1.59 | 0.114 | Heart failure |
| THIN Spain | Joint pain (77074) | 7.78 | 5 | 0.114 | Arthritis |
| THIN Spain | Anemia (439777) | 4.31 | 2.28 | 0.114 | Anemia |
| THIN Spain | Difficulty talking (4114720) | 1.5 | 0.4 | 0.114 | Hoarse voice |
| DA Germany | Pleural effusion (254061) | 0.77 | 0.05 | 0.113 | Pleural effusion |
| THIN Belgium | Gastroesophageal reflux disease (318800) | 9.65 | 6.58 | 0.113 | GI symptoms |

| | | | | | |
|---|---|---|---|---|---|
| EstBB | Asthma (317009) | 7.73 | 5 | 0.112 | Asthma symptoms |
| EstBB | Anxiety disorder (442077) | 5.45 | 3.18 | 0.112 | Anxiety/Depression |
| DA Germany | Dizziness and giddiness (433316) | 2.55 | 1.07 | 0.111 | Malaise |
| EstBB | Intervertebral disc disorder (75344) | 7.12 | 4.55 | 0.11 | Back pain |
| THIN UK | Productive cough -clear sputum (4060224) | 1.17 | 0.25 | 0.11 | Cough |
| DA Germany | Gastroesophageal reflux disease without esophagitis (4144111) | 1.53 | 0.46 | 0.108 | GI symptoms |
| CPRD GOLD | Respiratory tract infection (4170143) | 1.39 | 0.39 | 0.107 | Low respiratory infection |
| EstBB | Inflammatory disorder of digestive tract (4043371) | 7.42 | 4.85 | 0.107 | GI symptoms |
| THIN Belgium | Asthma (317009) | 4.93 | 2.87 | 0.107 | Asthma symptoms |
| THIN UK | Hoarse (4177176) | 1.02 | 0.19 | 0.107 | Hoarse voice |
| CPRD GOLD | Constipation (75860) | 3.67 | 1.93 | 0.106 | GI symptoms |
| CPRD GOLD | Infective pneumonia (443410) | 0.9 | 0.14 | 0.106 | Low respiratory infection |
| THIN Belgium | Gastro-esophageal reflux disease with esophagitis (30437) | 2.62 | 1.17 | 0.106 | GI symptoms |
| DA Germany | Disease of liver (194984) | 1.33 | 0.37 | 0.105 | Metastasis |
| DA Germany | Intercostal neuropathy (4046351) | 0.85 | 0.12 | 0.105 | Chest pain |
| THIN Belgium | Acute pharyngitis (25297) | 3.78 | 2.02 | 0.105 | Upper respiratory infection |
| THIN Romania | Osteoarthritis of hip (4079749) | 4.21 | 2.35 | 0.105 | Arthritis |
| EstBB | Acute upper respiratory infection (257011) | 10.9 | 7.88 | 0.104 | Upper respiratory infection |
| THIN Romania | Mixed asthma (4110051) | 1.36 | 0.39 | 0.104 | Asthma symptoms |
| THIN UK | Constipation (75860) | 3.61 | 1.91 | 0.104 | GI symptoms |
| THIN Spain | Abdominal pain (200219) | 6.18 | 3.93 | 0.103 | GI symptoms |
| THIN Spain | Iron deficiency anemia (436659) | 4.91 | 2.92 | 0.103 | Anemia |
| CPRD GOLD | Pain (4329041) | 2.93 | 1.44 | 0.102 | Pain (generally) |
| SIDIAP | Anemia (439777) | 2.37 | 1.05 | 0.102 | Anemia |
| DA Germany | Disorder of intestine (201618) | 0.96 | 0.19 | 0.102 | GI symptoms |
| DA Germany | Chronic gastritis (4225273) | 1.23 | 0.33 | 0.102 | GI symptoms |
| THIN Spain | Swelling / lump finding (443257) | 1.3 | 0.37 | 0.102 | Adenopathy |
| THIN Romania | Bronchopneumonia (256722) | 1.6 | 0.56 | 0.101 | Low respiratory infection |
| DA Germany | Respiratory failure (4256228) | 0.68 | 0.07 | 0.1 | Respiratory failure |
| THIN UK | Respiratory tract infection (4170143) | 1.2 | 0.33 | 0.1 | Low respiratory infection |

**Table S4: Standardised mean difference of risk factors and components of metabolic syndrome any time prior to 366 days before cancer diagnosis among lung cancer patients compared to age and sex matched controls.**

| Database | Concept name (concept ID) | Lung Cancer Patients (%) | Matched patients (%) | Standardised mean difference (SMD) | Risk Factor group | Metabolic Syndrome Group |
| --- | --- | --- | --- | --- | --- | --- |
| DA Germany | Chronic obstructive lung disease (255573) | 22.22 | 4.12 | 0.556 | COPD | |
| THIN Belgium | Chronic obstructive lung disease (255573) | 26.65 | 8.87 | 0.478 | COPD | |
| CPRD GOLD | Chronic obstructive lung disease (255573) | 14.64 | 3.57 | 0.392 | COPD | |
| THIN Spain | Emphysematous bronchitis (258780) | 17.96 | 5.58 | 0.391 | COPD | |
| SIDIAP | Nicotine dependence (4209423) | 25.45 | 10.93 | 0.383 | Smoking | |
| EstBB | Chronic obstructive lung disease (255573) | 23.18 | 9.39 | 0.38 | COPD | |
| THIN Belgium | Acute exacerbation of chronic obstructive airways disease (257004) | 11.54 | 2.13 | 0.38 | COPD | |
| DA Germany | Harmful pattern of use of nicotine (37110444) | 11.64 | 2.33 | 0.371 | Smoking | |
| THIN Spain | Tobacco dependence syndrome (437264) | 19.1 | 6.87 | 0.37 | Smoking | |
| DA Germany | Essential hypertension (320128) | 43.85 | 27.67 | 0.342 | | Hypertension |
| SIDIAP | Chronic obstructive lung disease (255573) | 17.24 | 6.42 | 0.34 | COPD | |
| THIN UK | Chronic obstructive lung disease (255573) | 10.23 | 2.8 | 0.305 | COPD | |
| DA Germany | Peripheral vascular disease (321052) | 8.87 | 2.14 | 0.298 | | PVD |
| THIN Romania | Chronic obstructive lung disease (255573) | 17.46 | 8.26 | 0.277 | COPD | |
| DA Germany | Pulmonary emphysema (261325) | 4.98 | 0.63 | 0.266 | COPD | |
| DA Germany | Chronic ischemic heart disease (315286) | 14.63 | 6.74 | 0.258 | | IHD |
| CPRD GOLD | Acute exacerbation of chronic obstructive airways disease (257004) | 6.23 | 1.43 | 0.252 | COPD | |
| THIN UK | Acute exacerbation of chronic obstructive airways disease (257004) | 6.96 | 1.9 | 0.248 | COPD | |
| EstBB | Atherosclerosis of arteries of the extremities (315558) | 12.42 | 5.61 | 0.239 | | PVD |

| | | | | | | |
|---|---|---|---|---|---|---|
| THIN Spain | Acute exacerbation of chronic obstructive bronchitis (46270376) | 8.28 | 2.89 | 0.236 | COPD | |
| DA Germany | Acute exacerbation of chronic obstructive airways disease (257004) | 4.1 | 0.57 | 0.235 | COPD | |
| EstBB | Chronic bronchitis (255841) | 12.12 | 5.76 | 0.224 | COPD | |
| DA Germany | Pure hypercholesterolemia (437827) | 14.69 | 7.84 | 0.218 | | Hyperlipidemia |
| EstBB | Chronic respiratory failure (314971) | 6.97 | 2.42 | 0.216 | COPD | |
| EstBB | Mixed asthma (4110051) | 15.15 | 8.33 | 0.213 | Asthma | |
| DA Germany | Asthma (317009) | 7.4 | 2.75 | 0.213 | Asthma | |
| EstBB | Asthma (317009) | 18.48 | 11.06 | 0.21 | Asthma | |
| DA Germany | Type 2 diabetes mellitus without complication (4193704) | 14.24 | 7.79 | 0.207 | | T2DM |
| DA Germany | Hyperlipidemia (432867) | 12.92 | 6.84 | 0.205 | | Hyperlipidemia |
| DA Germany | Chronic bronchitis (255841) | 4.27 | 1.08 | 0.199 | COPD | |
| SIDIAP | Pulmonary emphysema (261325) | 3.88 | 0.91 | 0.195 | COPD | |
| THIN UK | Moderate chronic obstructive pulmonary disease (4193588) | 4.17 | 1.08 | 0.194 | COPD | |
| CPRD GOLD | Moderate chronic obstructive pulmonary disease (4193588) | 4.06 | 1.05 | 0.192 | COPD | |
| SIDIAP | Peripheral vascular disease (321052) | 6.53 | 2.55 | 0.192 | | PVD |
| THIN Belgium | Intrinsic asthma (4145497) | 8.5 | 3.9 | 0.192 | Asthma | |
| CPRD GOLD | Mild chronic obstructive pulmonary disease (4196712) | 4.17 | 1.14 | 0.189 | COPD | |
| EstBB | Arteriosclerotic vascular disease (318443) | 11.97 | 6.52 | 0.189 | | Arteriosclerosis |
| THIN Italy | Emphysematous bronchitis (258780) | 4.57 | 1.37 | 0.189 | COPD | |
| THIN Spain | Chronic bronchitis (255841) | 4.47 | 1.36 | 0.186 | COPD | |
| THIN Spain | Peripheral vascular disease (321052) | 4.94 | 1.67 | 0.184 | | PVD |
| DA Germany | Hyperuricemia without signs of inflammatory arthritis and tophaceous disease (4098611) | 9 | 4.45 | 0.182 | | Hyperuricemia |
| SIDIAP | Acute exacerbation of chronic obstructive airways disease (257004) | 4.22 | 1.28 | 0.181 | COPD | |

| | | | | | | |
|---|---|---|---|---|---|---|
| THIN Romania | Acute exacerbation of chronic obstructive airways disease (257004) | 5.46 | 2.21 | 0.17 | COPD | |
| THIN Belgium | Chronic ischemic heart disease (315286) | 4.51 | 1.65 | 0.166 | | IHD |
| CPRD GOLD | Intermittent claudication (442774) | 3.67 | 1.19 | 0.162 | | PVD |
| CPRD GOLD | Peripheral vascular disease (321052) | 3.68 | 1.22 | 0.16 | | PVD |
| DA Germany | Alcohol dependence (435243) | 2.31 | 0.48 | 0.157 | Alcohol | |
| THIN UK | Mild chronic obstructive pulmonary disease (4196712) | 3.3 | 1.02 | 0.157 | COPD | |
| EstBB | Mixed simple and mucopurulent chronic bronchitis (4112826) | 4.09 | 1.52 | 0.156 | COPD | |
| SIDIAP | Alcohol abuse (433753) | 5.5 | 2.48 | 0.155 | Alcohol | |
| SIDIAP | Alcohol dependence (435243) | 3.8 | 1.35 | 0.155 | Alcohol | |
| THIN Italy | Mixed hyperlipidemia (438720) | 4.77 | 1.98 | 0.155 | | Hyperlipidemia |
| DA Germany | Nicotine dependence (4209423) | 1.84 | 0.27 | 0.154 | Smoking | |
| EstBB | Pulmonary emphysema (261325) | 3.03 | 0.91 | 0.153 | COPD | |
| DA Germany | Atherosclerosis of arteries of the extremities (315558) | 2.39 | 0.55 | 0.153 | | PVD |
| THIN Spain | Pulmonary emphysema (261325) | 2.54 | 0.63 | 0.153 | COPD | |
| DA Germany | Diabetes mellitus without complication (4008576) | 8.77 | 4.94 | 0.152 | | T2DM |
| THIN Spain | Alcohol abuse (433753) | 4.21 | 1.67 | 0.151 | Alcohol | |
| THIN Italy | Chronic bronchitis (255841) | 4.02 | 1.54 | 0.151 | COPD | |
| CPRD GOLD | Pulmonary emphysema (261325) | 1.98 | 0.37 | 0.15 | COPD | |
| SIDIAP | Chronic obstructive pulmonary disease with acute lower respiratory infection (4110056) | 3.03 | 0.94 | 0.15 | COPD | |
| THIN Spain | Disorder of lung (257907) | 1.94 | 0.35 | 0.15 | COPD | |
| THIN Belgium | Pure hypercholesterolemia (437827) | 28.75 | 22.46 | 0.144 | | Hyperlipidemia |
| THIN Italy | Essential hypertension (320128) | 18.67 | 13.45 | 0.143 | | Hypertension |
| EstBB | Hypertensive heart disease with congestive heart failure (314378) | 31.52 | 25.15 | 0.142 | | Hypertension |
| SIDIAP | Chronic bronchitis (255841) | 3.62 | 1.44 | 0.139 | COPD | |

| | | | | | | |
|---|---|---|---|---|---|---|
| SIDIAP | Primary malignant neoplasm of bladder (196360) | 3.35 | 1.3 | 0.136 | Other cancer | |
| DA Germany | Coronary arteriosclerosis (317576) | 6.56 | 3.58 | 0.136 | | IHD |
| DA Germany | Alcohol abuse (433753) | 1.9 | 0.44 | 0.136 | Alcohol | |
| DA Germany | Chronic respiratory failure (314971) | 1.21 | 0.13 | 0.133 | COPD | |
| THIN Belgium | Essential hypertension (320128) | 41.87 | 35.46 | 0.132 | | Hypertension |
| THIN Italy | Acute exacerbation of chronic obstructive bronchitis (46270376) | 2.86 | 1.04 | 0.132 | COPD | |
| EstBB | Hyperlipidemia (432867) | 5.3 | 2.73 | 0.131 | | Hyperlipidemia |
| DA Germany | Gout (440674) | 3.87 | 1.71 | 0.131 | | Gout |
| THIN UK | Peripheral vascular disease (321052) | 2.38 | 0.76 | 0.131 | | PVD |
| CPRD GOLD | Severe chronic obstructive pulmonary disease (4209097) | 1.7 | 0.39 | 0.129 | COPD | |
| THIN UK | Severe chronic obstructive pulmonary disease (4209097) | 1.7 | 0.39 | 0.129 | COPD | |
| DA Germany | Steatosis of liver (4059290) | 5.03 | 2.58 | 0.128 | | Liver steatosis |
| THIN Belgium | Cerebrovascular accident (381316) | 3.36 | 1.42 | 0.127 | | CVD |
| DA Germany | Angina pectoris (321318) | 3.78 | 1.72 | 0.126 | | IHD |
| THIN UK | Intermittent claudication (442774) | 1.98 | 0.57 | 0.126 | | PVD |
| THIN UK | Pulmonary emphysema (261325) | 1.43 | 0.28 | 0.125 | COPD | |
| DA Germany | Mucopurulent chronic bronchitis (257905) | 2.05 | 0.64 | 0.123 | COPD | |
| THIN Romania | Chronic obstructive pulmonary disease with acute lower respiratory infection (4110056) | 3.65 | 1.67 | 0.123 | COPD | |
| THIN Italy | Chronic ischemic heart disease (315286) | 5.37 | 2.97 | 0.12 | | IHD |
| EstBB | Old myocardial infarction (314666) | 11.21 | 7.73 | 0.119 | | IHD |
| DA Germany | Renal failure syndrome (192359) | 3.15 | 1.38 | 0.119 | | CKD |
| THIN Romania | Simple chronic bronchitis (261889) | 7.44 | 4.64 | 0.118 | COPD | |
| DA Germany | Disorder of carotid artery (4153380) | 3.1 | 1.37 | 0.117 | | Arteriosclerosis |
| EstBB | Simple chronic bronchitis (261889) | 6.06 | 3.64 | 0.113 | COPD | |

| | | | | | | |
|---|---|---|---|---|---|---|
| EstBB | Chronic ischemic heart disease (315286) | 14.85 | 11.06 | 0.113 | | IHD |
| EstBB | Gout (440674) | 13.48 | 9.85 | 0.113 | | Gout |
| SIDIAP | Disorder of lung (257907) | 1.57 | 0.44 | 0.113 | COPD | |
| DA Germany | Disorder of cardiovascular system (134057) | 2.56 | 1.06 | 0.113 | | CVD |
| DA Germany | Visual disturbance (374034) | 2.71 | 1.16 | 0.113 | | |
| DA Germany | Disorder of lipid metabolism (437530) | 3.19 | 1.5 | 0.112 | | Hyperlipidemia |
| SIDIAP | Atherosclerosis of artery of lower limb (37110250) | 1.63 | 0.49 | 0.111 | | PVD |
| DA Germany | Old myocardial infarction (314666) | 3.5 | 1.73 | 0.111 | | IHD |
| EstBB | Chronic obstructive pulmonary disease with acute lower respiratory infection (4110056) | 2.73 | 1.21 | 0.11 | COPD | |
| DA Germany | Arteriosclerotic vascular disease (318443) | 2.38 | 0.98 | 0.109 | | Arteriosclerosis |
| DA Germany | Interstitial lung disease (4119786) | 0.94 | 0.14 | 0.109 | COPD | |
| THIN Italy | Disorder of carotid artery (4153380) | 3.26 | 1.59 | 0.109 | | Arteriosclerosis |
| SIDIAP | Primary malignant neoplasm of larynx (26052) | 0.97 | 0.16 | 0.108 | Other cancer | |
| DA Germany | Atherosclerosis of aorta (312934) | 1.8 | 0.64 | 0.106 | | Arteriosclerosis |
| DA Germany | Sleep apnea (313459) | 4.52 | 2.57 | 0.106 | | Sleep apnea |
| SIDIAP | Hyperlipidemia (432867) | 12.82 | 9.53 | 0.105 | | Hyperlipidemia |
| DA Germany | Acute myocardial infarction (312327) | 1.91 | 0.72 | 0.105 | | IHD |
| DA Germany | Mixed hyperlipidemia (438720) | 2.56 | 1.15 | 0.105 | | Hyperlipidemia |
| THIN Spain | Alcohol dependence (435243) | 1.54 | 0.49 | 0.105 | Alcohol | |
| THIN Italy | Benign essential hypertension (312648) | 8.33 | 5.66 | 0.105 | | Hypertension |
| SIDIAP | Acute-on-chronic respiratory failure (312940) | 1.41 | 0.42 | 0.104 | COPD | |
| THIN Romania | Mucopurulent chronic bronchitis (257905) | 2.54 | 1.14 | 0.104 | COPD | |
| DA Germany | Obesity (433736) | 8.69 | 6 | 0.103 | | Obesity |
| DA Germany | Disorder of respiratory system (320136) | 1.59 | 0.54 | 0.102 | COPD | |
| THIN Romania | Peripheral vascular disease (321052) | 7.3 | 4.87 | 0.102 | | PVD |
| CPRD GOLD | Asthma resolved (4036799) | 2.66 | 1.26 | 0.101 | Asthma | |

| | | | | | |
|---|---|---|---|---|---|
| EstBB | Adenocarcinoma of prostate (4161028) | 3.03 | 1.52 | 0.101 | Other cancer |
| THIN Spain | Bronchitis (256451) | 15.13 | 11.68 | 0.101 | COPD |
| DA Germany | Metastatic malignant neoplasm (432851) | 1.87 | 0.74 | 0.1 | Other cancer |
